# Longitudinal sinonasal microbiome profiling for identification of bacterial acute exacerbations of chronic rhinosinusitis

**DOI:** 10.64898/2026.12.10.26368145

**Authors:** Joanna Szaleniec, Sylwia Bożek, Aldona Olechowska-Jarząb, Małgorzata Foryś, Marta Biel, Tomasz Kosciolek

## Abstract

**Background:** Acute exacerbations of chronic rhinosinusitis (AECRS) are frequently treated with antibiotics despite uncertain and potentially heterogeneous etiology. We investigated whether longitudinal microbiome profiling could distinguish episodes with evidence of bacterial involvement.

**Methods:** In this prospective longitudinal study, middle meatus swabs were collected from patients with chronic rhinosinusitis and healthy controls at baseline, during acute episodes, and after treatment. Samples underwent third-generation, full-length 16S rRNA gene sequencing, enabling species-level bacterial identification, and conventional culture.

**Findings:** We analysed 259 samples from 48 participants. In healthy controls, clinically diagnosed acute bacterial rhinosinusitis was associated with blooms of bacterial pathogens, whereas microbiome changes during acute viral rhinosinusitis resembled baseline fluctuations. Using an automated bloom detection method, we identified bacterial blooms in only 26% of AECRS episodes. These blooms predominantly involved species associated with acute bacterial rhinosinusitis. Conventional cultures sometimes missed blooming species while recovering persistent colonisers, particularly *Staphylococcus aureus*. In AECRS episodes without detectable blooms, cultures frequently yielded organisms already present at baseline, suggesting that their isolation was not necessarily linked to the acute episode.

**Interpretation:** AECRS episodes exhibit distinct microbiological patterns, and positive cultures alone may not establish bacterial causation. Longitudinal detection of bacterial blooms could help identify episodes associated with bacterial involvement, potentially improving antibiotic stewardship. Larger studies and clinical trials are needed to establish its clinical utility.

**Funding:** National Science Centre, Poland (NCN)

**Research in context:** *Evidence before this study:* To assess microbiome dynamics in acute rhinosinusitis (ARS) and acute exacerbations of chronic rhinosinusitis (AECRS), we searched PubMed for studies published from Jan 1, 1995, to Aug 31, 2026, using “rhinosinusitis”, “sinusitis”, “sinus”, “exacerbation”, “microbiome”, “microbiota”, and “bacteria”. Evidence on microbiome shifts in bacterial versus non-bacterial episodes remains limited. No established method distinguishes bacterial from non-bacterial acute exacerbations of chronic rhinosinusitis, therefore most episodes are treated with antibiotics, potentially contributing to antibiotic overuse. Most sequencing studies sampled acute episodes or post-treatment visits, without pre-exacerbation samples. Thus, episode-related changes could not be separated from baseline profiles. Most studies used short-read 16S rRNA sequencing, often limiting identification to genus level, although species within a genus can differ in pathogenic potential (eg. *Staphylococcus aureus* versus *Staphylococcus epidermidis*).

*Added value of this study:* This study is one of the first and the largest to track species-level changes in the sinonasal microbiome in both healthy individuals and patients with chronic rhinosinusitis, during stable periods, acute episodes, and antibiotic treatments. We propose a new definition and method to identify bacterial blooms - sudden increases in relative abundance of a single bacterial species - that may signal a bacterial cause of worsening symptoms. Clinical guidelines help distinguish bacterial from non-bacterial acute rhinosinusitis in healthy people, but equivalent criteria are lacking for exacerbations of chronic rhinosinusitis. Routine culture sometimes failed to identify the blooming species, instead reflecting baseline colonisation, particularly in *Staphylococcus aureus* carriers. If validated, this approach could help identify episodes involving bacteria and support decisions about antibiotic treatment.

*Implications of all the available evidence:* Detecting blooms may help identify acute exacerbations of chronic rhinosinusitis in which bacteria contribute to symptoms. Our approach requires validation in larger cohorts, followed by trials testing antibiotic benefit in bloom versus non-bloom exacerbations of chronic rhinosinusitis. If validated, the routine clinical use of full-length 16S rRNA sequencing could enable faster, more precise diagnosis and improve antibiotic stewardship by reducing unnecessary prescribing or supporting narrower-spectrum treatment when antibiotics are indicated.

## Introduction

Rhinosinusitis is one of the most common indications for prescribing antibiotics and a major contributor to antibiotic overuse[1,2]. Current literature provides clear guidelines when antibiotics should and should not be used in acute rhinosinusitis[3]. In contrast, the principles of antibiotic treatment in chronic rhinosinusitis and its exacerbations remain unclear, largely due to a limited understanding of the role of bacteria in its pathophysiology[4].

Acute rhinosinusitis (ARS) is extremely common and its etiology is usually infectious. It is defined as nasal congestion, discharge, pain or pressure in the sinuses and/or smell impairment that does not exceed 12 weeks in a previously healthy individual. Most incidents are mild and self-limiting. If the symptoms are not severe and do not last longer than 10 days, ARS is considered a viral infection (acute viral RS, AVRS or “common cold”) and only symptomatic treatment is recommended. If the symptoms last longer than 10 days or worsen after 5 days, the episode is defined as acute postviral RS (APVRS) and treated with nasal steroids. Only 0,5-2% of ARS episodes are believed to have bacterial etiology. The clinical diagnosis of acute bacterial RS (ABRS) requires at least 3 of the following symptoms: fever, purulent nasal discharge, worsening after initial improvement, severe pain (frequently unilateral), elevated inflammatory markers. According to current recommendations, only ABRS should be treated with antibiotics[3].

On the contrary, chronic rhinosinusitis (CRS) is not initiated by bacterial or viral infection and indications to use antibiotics in CRS are highly controversial. The symptoms of CRS are similar to those of ARS but last for at least 12 weeks and their origin is entirely different. Long lasting dysfunction of the epithelial barrier which leads to chronic inflammation is induced by an interplay of endogenous and exogenous factors that vary from person to person[3].

The role of the sinonasal microbiome in CRS has not been elucidated despite intensive research over the last decades. Although the impact of bacteria on the pathogenesis of CRS is unclear, patients with CRS frequently receive antibiotics despite current guidelines recommending against it[1].

Antimicrobial therapy is currently the mainstay of treatment for acute exacerbations of CRS (AECRS) despite lacking clinical evidence to support this practice. There is no uniformly accepted definition of AECRS. Usually it is defined as the worsening of symptoms with subsequent return to baseline CRS symptom intensity, often after intervention with corticosteroids and/or antibiotics[3–6]. In the past, most episodes of AECRS were attributed to bacterial infections which was further supported by the fact that bacteriological examinations frequently yielded pathogens during exacerbations. However, similar pathogens are often isolated from patients with CRS also in the absence of exacerbations[7] so a positive result of bacterial culture does not prove a bacterial origin of the worsening of symptoms. Currently, it is assumed that AECRS is likely multifactorial. Many episodes may be caused by viruses or other factors, therefore not requiring antibiotic treatment. However, unlike in ARS, the clinical features differentiating bacterial and nonbacterial AECRS have not been established. As a result, most patients with AECRS receive antibiotics[4].

The goal of our study was to define the patterns of sinonasal microbiome changes at baseline and during episodes of bacterial and nonbacterial ARS. We subsequently compared these patterns with microbiome shifts observed in AECRS. This comparison was intended to explore whether distinct microbiome patterns might help identify episodes potentially associated with bacterial infection versus those in which other factors may play a role.

In this study, we used ONT full-length 16S rRNA gene sequencing, which offers improved species-level taxonomic resolution compared with conventional short-read approaches. The latter have traditionally predominated in sinonasal microbiome research[8] but typically provide taxonomic resolution only at the genus level. To date, only a few studies have employed full-length 16S rRNA gene sequencing to investigate the sinonasal microbiome[9–16].

We decided to use full-length 16S rRNA sequencing to improve species-level resolution, while the targeted amplicon approach minimizes sequencing of host DNA, which can be abundant in low-biomass respiratory samples such as nasopharyngeal or sinonasal swabs[17].

Therefore, our study provides new insights not only into the temporal dynamics of the sinonasal microbiome at baseline and during exacerbations, but also into its taxonomic composition in health and disease at the species level.

## Methods

### Study design

This study was a longitudinal prospective observational investigation of the sinonasal microbiome in adult patients with chronic rhinosinusitis (CRS) and healthy controls.

Participants were sampled at the University Hospital in Krakow, Poland, between October 2022 and September 2025. Information about the study was disseminated through the hospital’s Department of Otolaryngology outpatient clinic and internal mass-mailing system. Consequently, the study population consisted primarily of outpatient clinic patients, hospital employees, and individuals from their personal networks. This design maximized compliance with the study protocol which required frequent visits in the University Hospital for sampling.

Participants were classified as having CRS if they met the diagnostic criteria described in EPOS 2020[3]. Patients who had symptoms of CRS and a computed tomography Lund-Mackay score (LMS)[18] of at least 4 on any baseline CT scan were considered “high-LMS CRS”. Participants with sinonasal complaints but a Lund-Mackay score (LMS) <4, and patients with complete postoperative resolution of CRS signs and symptoms were classified as “low-LMS CRS”.

Individuals were considered healthy if they had no clinical evidence of acute or chronic sinonasal disease and a score ≤20 in the SNOT-22 symptom questionnaire upon enrollment[19].

Eligibility required an interval of at least one month since the last course of antibiotic treatment and at least six months since the last sinus surgery.

### Sample collection

Samples were collected from the middle nasal meatus. At each visit, two swabs were obtained on the same side: one for bacterial culture and one for sequencing. Samples for sequencing were stored at −80 °C until DNA extraction.

Baseline sinonasal microbiome samples were collected at approximately 3-months intervals (median interval: 106 days; range: 35–567 days; see Supplementary Table 1 for details). Baseline was defined as the healthy state for the control group and the periods of clinical stability for the CRS group.

Additional samples were collected in cases of ARS or AECRS, as well as after any antibiotic therapy (either prescribed for sinonasal complaints or any other indications - “off-target”).

Patients were followed until at least four samples had been collected. The follow-up period was extended in cases of acute sinonasal episodes or antibiotic exposure to ensure the collection of at least one baseline sample approximately three months after the event. The median follow-up duration was 380 days (range: 190–1054 days).

Samples from participants who were lost to follow-up and did not complete at least four visits were excluded from the subsequent analyses.

### Clinical and demographic data collection

Metadata collected at enrollment included demographics; comorbidities (asthma, aspirin exacerbated respiratory disease [AERD], gastroesophageal reflux [GERD], allergies) and smoking status as reported by the participants; computed tomography with Lund-Mackay scoring (if available)[18], endoscopic examination of the sinonasal cavity with assessment of the nasal polyp score (NPS)[20] and modified Lund-Kennedy endoscopic score[21]; and total IgE levels and tissue and blood eosinophilia (if available).

At each visit, the participants assessed their symptoms using a visual analogue scale (VAS; 0-10, with higher score indicating more severe symptoms) and the SNOT-22 questionnaire (0-110, with higher score indicating greater symptom severity) [22]. Information on recent medication use was also collected. As the study was strictly observational, participation did not influence patient management, which was tailored individually according to clinical need. In cases of ARS or AECRS, symptoms indicative of bacterial infection, duration of illness, and resolution with or without antibiotics were carefully documented. Types of rhinosinusitis and exacerbations (AVRS, APVRS, ABRS, CRS, AECRS) were defined according to EPOS 2020[3].

### Microbiology

Swabs for aerobic bacterial culture were collected using Amies-type transport sets. Microorganisms were cultured on solid media: Columbia Agar with 5% sheep blood, MacConkey Agar, Chocolate Agar, and TSB broth (bioMérieux). Incubation was performed at 35°C ± 2°C in an atmosphere enriched with 5% CO₂.

Following incubation, single colonies were isolated for identification using matrix-assisted laser desorption/ionization time-of-flight mass spectrometry (MALDI-TOF MS, Bruker Daltonics)[23,24].

Samples were prepared according to the manufacturer’s instructions: they were applied to a disposable plate, dried, and treated with 1 µL of 70% formic acid. After re-drying, 1 µL of matrix solution (containing acetonitrile, trifluoroacetic acid, and water) was applied. Spectra were analyzed using MALDI Biotyper MBT Compass HT IVD software (version 5.2), which provided reliable identification of isolates at the species or genus level. Classification was based on a score value > 2.0. The system was calibrated using BTS to ensure the reliability of the identification.

Antibiotic susceptibility testing and basic resistance phenotypes were determined using the Kirby-Bauer disk diffusion method on Mueller-Hinton Agar or Mueller-Hinton Agar with 5% horse blood and 20 mg/l NAD. The tests were performed in accordance with the current EUCAST guidelines[25–28].

### Positive and negative controls

A positive control comprising nine previously identified bacterial strains isolated from study participants was used to assess the qualitative detection of expected bacterial taxa by sequencing and the bioinformatics pipeline. The banked strains were revived by inoculation into BHI broth, after which pure working cultures were obtained on solid medium (Columbia agar with 5% sheep blood). Growth, colony morphology, culture purity, and consistency of the culture characteristics with the expected profile of each strain were assessed. Next, individual suspensions were prepared at 0.5 McFarland standard and combined in equal proportions to obtain the final microbial standard with a defined volume of 1 mL. Computational taxonomic classification was performed at the species level. Results of the positive control analysis are presented in Supplementary Figure 1.

Negative controls included a sampling blank and a sequencing blank. The sampling blank was collected by opening and closing an unused swab near the participant’s face without inserting it into the nasal cavity and was subsequently processed identically to the clinical samples [17,29]. The sequencing blank consisted of a DNA extraction blank prepared without a swab and served as a negative control for the entire workflow (Supplementary Figure 2).

### DNA extraction and FL-ONT 16S rRNA gene sequencing

DNA was extracted from nasopharyngeal swabs using DNeasy PowerSoil Pro Kit (Qiagen, Hilden, Germany) according to the instructions provided by the manufacturer. Purity of the obtained DNA isolates was assessed with the Nanodrop 8000 spectrophotometer and DNA concentration was measured with the Qubit dsDNA High Sensitivity Assay on a Qubit fluorometer (Thermo Fisher Scientific, Waltham, MA, USA).

Full-length 16S rRNA gene libraries, covering the V1–V9 hypervariable regions, were prepared using the 16S Barcoding Kit 24 V14 (SQK-16S114.24; Oxford Nanopore Technologies, Oxford, UK) with the following modifications to the manufacturer’s protocol: 1) 40 ng of DNA was used as input; 2) we changed PCR master mix to the Q5® Hot Start High-Fidelity 2X Master Mix (New England Biolabs, Ipswich, MA, USA); 3) PCR cycling conditions were as follows: initial denaturation at 98 °C for 30 s, 30 cycles of 10 s at 98 °C, 30 s at 55 °C, 2 mins at 65 °C, final extension at 65 °C for 5 mins and hold at 4 °C. PCR products were quantified on a Qubit fluorometer and pooled equimolarly in batches of 22-24 samples. Pools were then purified using AMPure XP Beads and quantified using Qubit. 80-100 fmols of barcoded amplicons was taken forward for attachment of the Rapid adapter. Finally, each pool was sequenced on a separate MinION R10.4.1 flow cell on a GridION device. Basecalling was carried out in real time using the high-accuracy model in MinKNOW (v25.03.7) with Dorado (v7.8.3).

Full-length 16S rRNA gene sequencing was selected to provide improved taxonomic resolution at the species level while minimizing sequencing of host DNA, which is particularly abundant in low-biomass respiratory samples such as nasopharyngeal or sinonasal swabs[17].

### Preprocessing and taxonomic classification

Raw FASTQ files were merged per barcode using fastcat (v0.22.1)[30]. Read quality was assessed with NanoQC (v0.10.0)[31]. Adapter trimming was performed automatically during sequencing for all runs except the first sequencing run, for which reads were trimmed using chopper (v0.10.0)[31]. Based on the NanoQC results, the first 70 bp and the last 40 bp were removed from reads.

To remove host-derived sequences, all preprocessed reads were aligned against the human reference genome using minimap2 (v2.30-r1287)[32]. Reads mapping to the human genome (GRCh38) with a mapping quality (MAPQ) >10 were discarded prior to taxonomic analysis. Almost all detected reads were bacterial in the nine-species bacterial positive control, indicating that the host-filtering procedure did not result in false-positive removal of bacterial reads (Supplementary Figure 3).

Taxonomic classification was performed using PRONAME (v2.1.2)[33], an open-source pipeline for processing Oxford Nanopore Technologies metabarcoding data, with the pre-built Greengenes2 database (2022.10)[34]. Within the pipeline, only reads with a quality score ≥15 and lengths between 800 and 1700 bp were retained for downstream analysis. The remaining reads were processed using the refine step, in which sequences were clustered using VSEARCH[35] at a cluster identity threshold (*clusterid*) of 0.97. Representative centroid sequences from each cluster were subsequently polished with Medaka[36] to generate error-corrected consensus sequences, followed by chimera removal. Taxonomic assignment was performed using a minimum sequence identity of 97% and a minimum query coverage of 80%. A complete list of pipeline parameters is provided in Supplementary Table 2-5. After preprocessing, samples contained a median of 116,941 reads (range: 2,658 - 298,168). The median abundance of unassigned reads after taxonomic classification was 1.81%

### Datasets

The initial dataset comprised 300 samples, including negative and positive controls, with a total of 1,836 bacterial species identified. The following filtering steps were applied to obtain the final dataset for downstream analyses. Samples from one subject were excluded from the final cohort due to the limited number of samples (n = 3). Samples with less than 1,000 sequencing reads or from participants with a diagnosis of diabetes were also excluded (see Results *Exclusion of outlier samples from patients with diabetes*).

Two datasets were generated: (i) a non-rarefied dataset comprising 293 samples, used for differential abundance, core microbiome and blooms analyses, and (ii) a rarefied dataset comprising 292 samples, generated by random subsampling to 10,000 reads per sample for alpha and beta diversity analyses. After excluding samples from participants with diabetes, the corresponding datasets contained 259 and 258 samples, respectively. Rarefaction depth was selected based on alpha-rarefaction curves generated in QIIME 2, balancing sequencing depth and sample retention (Supplementary Fig. 4). An overview of the sample filtering procedure and the preparation of datasets for downstream analyses is presented in Supplementary Figure 5. The numbers of samples and species at each stage of data processing are summarized in Supplementary Table 6.

### Statistics

Participant characteristics were summarised as medians with minimum-maximum ranges for continuous variables and counts with percentages for categorical variables. Sample sizes are reported separately as numbers of participants, samples and where applicable, episodes or sample pairs in the corresponding tables and figure legends. The threshold for statistical significance was P < 0.05, using adjusted P values where multiple-comparison correction was applied. Boxplots show medians and interquartile ranges, with whiskers extending to the most extreme observations within 1.5 times the interquartile range of the lower and upper quartiles.

Because the study involved repeated sampling of the same participants over time, analyses of Shannon alpha diversity and sequencing batch effects used linear mixed-effects models with participant-specific random intercepts. Study group was included as a fixed effect in both analyses, with sequencing batch additionally included in the models assessing batch effects.

Metadata were standardised before data preprocessing and downstream analysis, guided by MIxS terminology and Qiita and QIIME 2 metadata recommendations[37–39]. Missing or inapplicable metadata values were annotated using terminology adapted from the International Nucleotide Database Collaboration (INSDC) missing-value reporting vocabulary[40]. The labels “missing: not collected”, “missing: not provided”, “missing: restricted access” and “missing: not applicable” were used to distinguish the reasons why values were unavailable or inapplicable. For some SNOT-22 items, if they were incomplete, a total score was imputed from the mean of the rest of completed items [22]. A reusable spreadsheet template containing the metadata columns is provided in Supplementary File S1. The manuscript was checked against the Strengthening the Reporting of Observational Studies in Epidemiology (STROBE) checklist.

Analyses were performed in Jupyter notebooks using Python 3.10.18, mainly using pandas (2.2.2), NumPy (2.2.6), SciPy (1.15.2), scikit-bio (0.7.0) and statsmodels (0.14.5) for statistical and microbiome analyses. Figures were generated using Matplotlib (3.10.3), seaborn (0.13.2) and Plotly (6.2.0).

### Batch effect assessment

Batch was defined as the combination of sequencing run and pool. The distribution of study groups across batches was summarised using the number of unique participants in each batch (Supplementary Figure 6A). Batch effects in baseline samples were assessed using linear mixed-effects models for each of the first three PCoA axes (PC1-PC3). No statistically significant batch effects were detected on the PCoA axes after Holm correction (all adjusted p ≥ 0.149; Supplementary Figure 6B).

### Characterization of the sinonasal microbiome

Characterization of the sinonasal microbiome was performed only on baseline samples from controls, patients with low-LMS and high-LMS CRS. Alpha and beta diversity analyses were performed using the rarefied taxonomic abundance dataset, whereas core microbiome, the most abundant and prevalent taxa analyses were conducted using the non-rarefied dataset.

Beta diversity was characterized using Bray-Curtis and Jaccard dissimilarities and visualized by PCoA. Taxon vectors were overlaid as biplots, with the six taxa having the largest vector magnitudes in the first two principal coordinates displayed for each ordination.

Alpha diversity was calculated using the Shannon index. Between-group differences in alpha diversity were assessed using a linear mixed-effects model with study group as a fixed effect and a participant-specific random intercept. The model was fitted using restricted maximum likelihood. Pairwise group contrasts were evaluated using two-sided Wald tests, with Holm correction for multiple comparisons.

The core microbiome was defined using the following criteria: a taxon was required to have a relative abundance ≥0.1% in all baseline samples from an individual participant and to meet this criterion in ≥70% of participants in each study group. The most abundant and prevalent taxa were additionally characterized independently of the core microbiome criteria. Prevalence was defined as the percentage of baseline samples with a non-zero abundance of each taxon. These descriptive summaries were generated without applying the abundance or participant-level prevalence thresholds used to define the core microbiome.

### Ethics

All participants provided their written consent to participate prior to enrollment. Ethical approval from the Jagiellonian University Bioethics Committee (1072.6120.51.2024) was obtained for this study.

## Results

Before analysis, an individual dashboard was generated for each participant to visualize the results of sequencing and culture in the context of symptom severity at all timepoints. All dashboards were manually reviewed to gain a better understanding of the data. Examples are shown in Supplementary Figure 7.

### Exclusion of outlier samples from patients with diabetes

During an exploratory analysis, we identified outlier samples. The PCoA plot based on Jaccard dissimilarity revealed eight outlier samples originating from three patients with high-LMS CRS (Supplementary Figure 8). These samples were dominated by anaerobic bacteria, including *Prevotella oris*, *Fusobacterium nucleatum*, and *Parvimonas micra.* Notably, all three patients were diabetic (mostly uncontrolled) and there was a suspicion of odontogenic CRS. Subsequently, all subjects with diabetes (n = 7) were excluded from downstream analyses.

### Characterization of the study cohort

A total of 30 patients with CRS and 18 healthy control subjects were included in the study, after exclusion of patients with diabetes. In the group with CRS, 14 patients presented with less severe disease (low-LMS CRS) and 16 patients had a more severe disease (high-LMS CRS) as described in the Methods section. The characteristics of the final cohort analyzed in this study are summarized in Table 1 and Figure 1.

**Table 1.** Cohort characteristics. Number of samples: 259. Number of subjects: 48. Subjects with diabetes were excluded from the final analysis. In addition, one subject with only two high-quality samples was excluded.

| **Variable** | **Control** | **Low-LMS CRS** | **High-LMS CRS** |
|---|---|---|---|
| **Number of subjects** | 18 | 14 | 16 |
| **Number of samples** |  |  |  |
| Total number of samples, n | 104 | 67 | 88 |
| Mean samples per subject, n | 5.8 | 4.8 | 5.5 |
| Median samples per subject, n (min–max) | 6 (4–10) | 4 (4–7) | 6 (4–9) |
| Baseline samples, n (%) | 80 (77%) | 52 (78%) | 70 (80%) |
| Antibiotic samples, n (%) | 9 (9%) | 3 (4%) | 7 (8%) |
| ARS and AECRS samples, n (%) | 15 (14%) | 12 (18%) | 11 (12%) |
| **Median (min–max)** |  |  |  |
| Age [years] | 47 (26–76) | 42 (27–69) | 54 (28–75) |
| Number of previous ESS | 0 (0–0) | 0 (0–1) | 1 (0–3) |
| Lund Mackay CT score | 0 (0–1) | 1 (0–6) | 11 (4–24) |
| **N (% within the study group)** |  |  |  |
| Female | 14 (78%) | 7 (50%) | 8 (50%) |
| Male | 4 (22%) | 7 (50%) | 8 (50%) |
| Nasal polyps | 0 (0%) | 0 (0%) | 9 (56%) |
| Asthma | 0 (0%) | 0 (0%) | 5 (31%) |
| AERD | 0 (0%) | 0 (0%) | 4 (25%) |
| Allergy | 2 (11%) | 3 (21%) | 7 (44%) |
| Current smoker | 3 (17%) | 0 (0%) | 4 (25%) |

**Figure 1.**
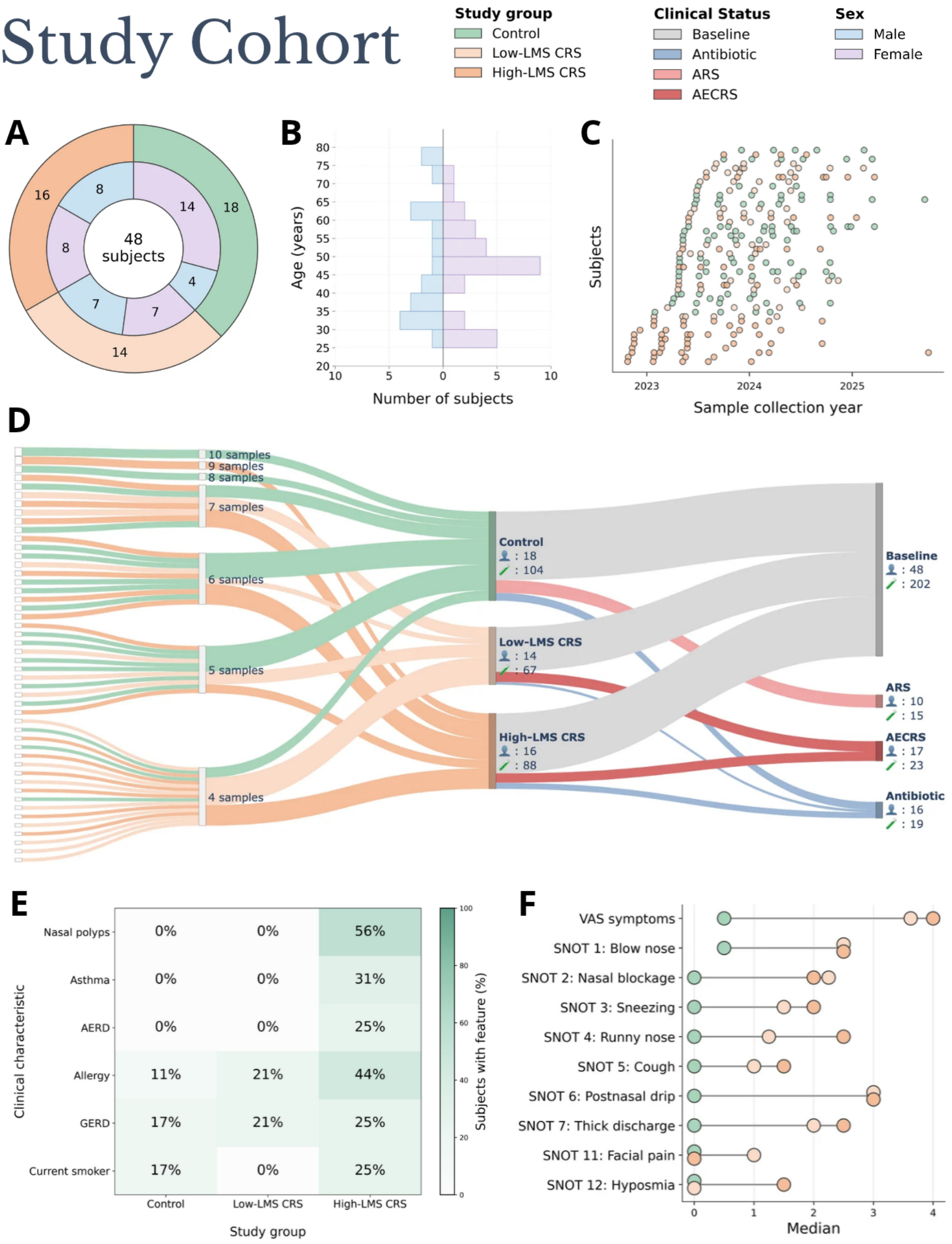
The characteristics of the final cohort analyzed in this study. **(A)** Distribution of subjects by study group and sex within each group. Numbers indicate subject counts. **(B)** Age distribution across study groups combined, shown in 5-year intervals for males and females. **(C)** Sample collection timeline. Each point represents a sample, colored by study group. Each row represents a subject, ordered by the date of their first sample collection. **(D)** Sankey diagram linking individual subjects, the number of samples collected per subject, study groups, and clinical status at sample collection. Link widths are proportional to the number of samples. Labels indicate the numbers of unique subjects and samples within each study group and clinical status. Subjects may contribute samples to more than one clinical status category, but each subject belongs to only one study group. **(E)** Percentage of subjects with each clinical characteristic within each study group. **(F)** Median symptom scores by study group for the VAS and selected SNOT items.

### Characterization of the sinonasal microbiome

#### Sinonasal microbiome diversity

Sinonasal microbiome diversity was assessed in terms of within-sample diversity (alpha diversity) and differences in community composition between samples (beta diversity).

For Bray-Curtis and Jaccard beta-diversity representations PCoA revealed substantial overlap among controls, low-LMS CRS, and high-LMS CRS (Figure 2A). Across all clinical groups, within-person microbiome dissimilarity was lower than between-person dissimilarity for both Jaccard and Bray-Curtis metrics (Supplementary Figure 9A), supporting the presence of individual-specific sinonasal microbiome profiles.

**Figure 2.**
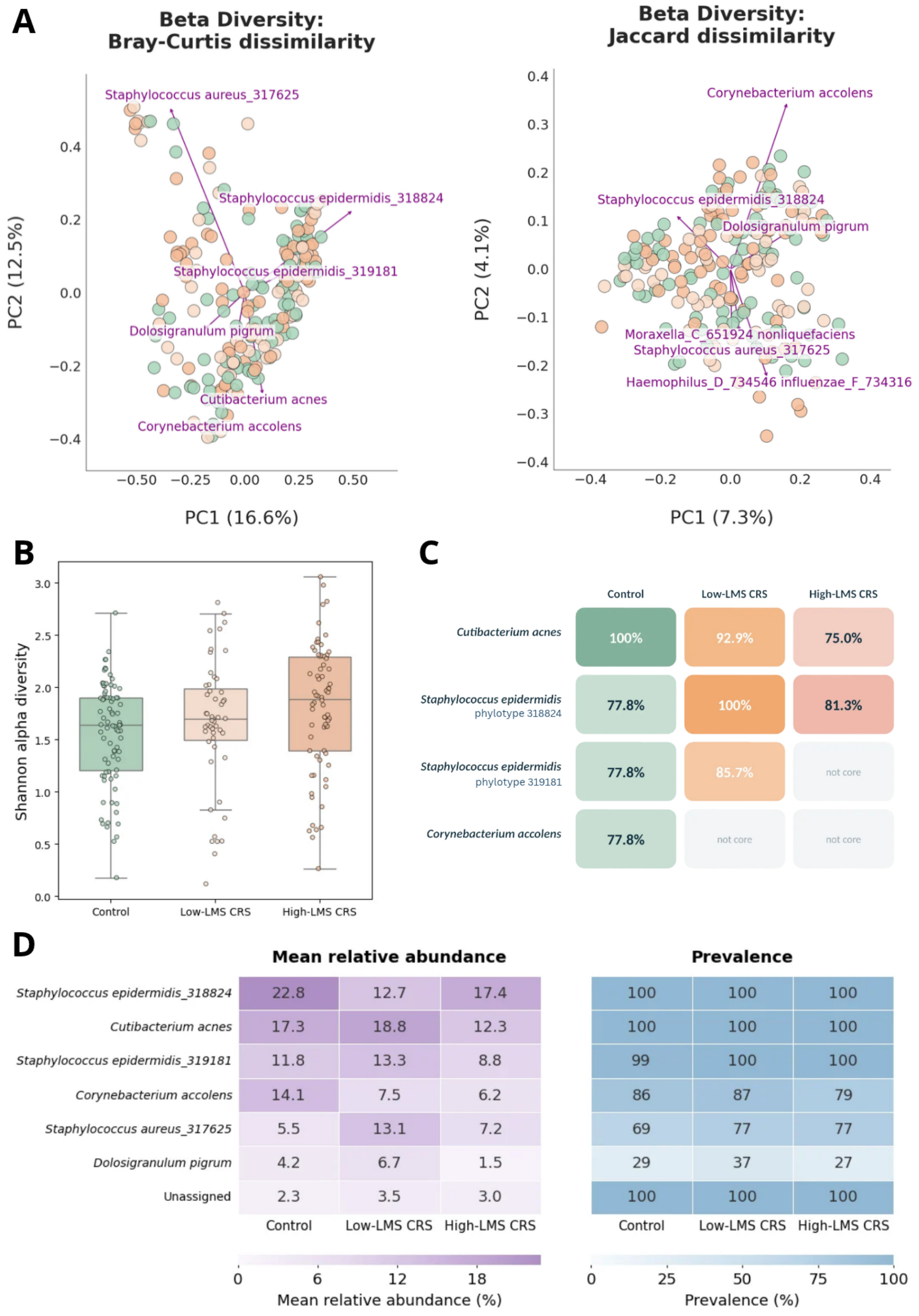
Baseline sinonasal microbiome diversity, core taxa, and the most prevalent and abundant taxa in controls and patients with low-LMS or high-LMS CRS. **(A)** Principal coordinates analysis biplots based on Bray-Curtis dissimilarity (left) and Jaccard dissimilarity (right). Each point represents a baseline sample. Purple arrows represent the six taxon vectors with the largest magnitudes in the first two coordinates of each ordination, rescaled for visualization. Axis labels indicate the percentage of variation explained. **(B)** Shannon alpha diversity. Points represent individual baseline samples. Pairwise comparisons using a linear mixed-effects model with a participant-specific random intercept were not significant after Holm correction. **(C)** Sinonasal core microbiome. Percentages represent the proportion of participants in each study group for whom a taxon met both the relative abundance threshold (≥0.1%) and the within-participant prevalence threshold (100% of available baseline samples). Taxa with a subject-level prevalence of ≥70% were classified as core within that group. “not core” indicates failure to meet this definition, however, it does not imply that the taxon was absent from all participants in that study group. **(D)** Mean relative abundance and prevalence of the displayed taxa and the unassigned category. Prevalence was defined as the percentage of baseline samples with a non-zero abundance of each taxon.

Shannon alpha-diversity was numerically higher in the high-LMS CRS group (Figure 2B), no pairwise comparison was statistically significant after accounting for repeated measurements and applying Holm correction (details in Supplementary Note 9). In addition, individual alpha diversity trajectories over time, with samples colored according to clinical status, are shown in Supplementary Figure 9B.

PCoA plots based on Bray-Curtis and Jaccard dissimilarities, with samples colored by Shannon diversity, are presented in Supplementary Figure 9C.

#### Core sinonasal microbiome

To define the core sinonasal microbiome, we imposed relative abundance and prevalence criteria. We defined core taxa within each study group using two sequential criteria. First, a taxon had to have a relative abundance of ≥0.1% in every baseline sample from an individual participant. Second, this participant-level criterion had to be met by at least 70% of participants in that group. A universal core taxon was defined as a taxon that met the relative abundance criterion in every baseline sample from every participant within a given study group.

Stratification by clinical status revealed distinct patterns of core microbiome across groups. Controls demonstrated the highest number of core taxa. *Cutibacterium acnes* was a universal core taxon. Two phylotypes of *Staphylococcus epidermidis* (318824 and 319181) met the core threshold at 77.8% prevalence. *Corynebacterium accolens* was identified as part of the core microbiome exclusively in controls (77.8% subject prevalence). In the low-LMS CRS group, *S. epidermidis* (318824) was a universal core taxon (100% subject prevalence). *C. acnes* reached 92.9% subject prevalence, while the second *S. epidermidis* (319181) was present in 85.7% of subjects. In the high-LMS CRS group, no taxon achieved universal core status. *S. epidermidis* (318824) was the most prevalent core taxon (81.3% subject prevalence). *C. acnes* also met the core threshold at 75.0% subject prevalence. The results are summarized in Figure 2C and Supplementary Figure 10.

#### The most prevalent and abundant taxa

Beyond the core microbiome, we also characterized the most abundant and prevalent taxa irrespective of the core microbiome definition. Relative abundance and prevalence were calculated across all baseline samples within each study group, without applying the criteria used to define the core microbiome. These results are summarized in Figure 2D and Supplementary Table 7-9.

### Microbial blooms during acute sinonasal episodes

Over the course of the study, 38 acute sinonasal episodes were recorded (15 episodes of ARS in the control group and 23 episodes of AECRS in patients with CRS). During the analysis of acute rhinosinusitis (ARS) episodes in the control group, we observed two strikingly different patterns: some episodes were characterized by a transient pronounced dominance of a single bacterial species, whereas others showed only temporal fluctuations comparable to those observed between baseline samples (Figure 3B). Based on these observations, we developed a standardized definition of a “bacterial bloom” to allow consistent detection of such episodes during acute sinonasal episodes. We then assessed their clinical relevance by examining their associations with symptoms and bacterial culture results, and by exploring whether the bloom pattern could be indicative of a bacterial etiology of the episode. To enable automated detection of such blooms and to distinguish them from fluctuations observed at baseline, we defined a “bacterial bloom” according to the following criteria:

1. The bloom occurrence is associated with symptoms of ARS/AECRS.
2. The bloom-associated species is the most abundant taxon in the sample.
3. Its relative abundance is at least three times higher than that of the second most abundant taxon.
4. Its relative abundance is at least 50% in the sample.
5. Its relative abundance is at least two-fold higher than its median abundance in previous baseline samples. Candidate samples without a previous baseline sample were excluded from further evaluation. This criterion was included to distinguish transient blooms from persistent domination by a single taxon, which was observed at baseline in several participants.
6. An ablation analysis was performed by computationally removing the putative bloom-associated taxon from the acute-episode sample, renormalizing the relative abundances of the remaining taxa, and recalculating Bray-Curtis dissimilarity to the participant’s last baseline sample collected before the episode. Thus, after removal of the bloom-associated taxon, the remaining microbial community should be closer to the participant’s baseline sample. This criterion was used to distinguish blooms driven by increase in relative abundance of a single taxon from broader changes in microbial community composition or fluctuations of baseline microbial community.

Based on longitudinal sampling, bacterial blooms were further classified as either:

- ***Appearance blooms*** - in which the bloom-associated taxon was absent in the previous sample.
- ***Expansion blooms*** - in which the bloom-associated taxon was present in the previous sample.

The method and an example of its application are illustrated in Figure 3.

**Figure 3.**
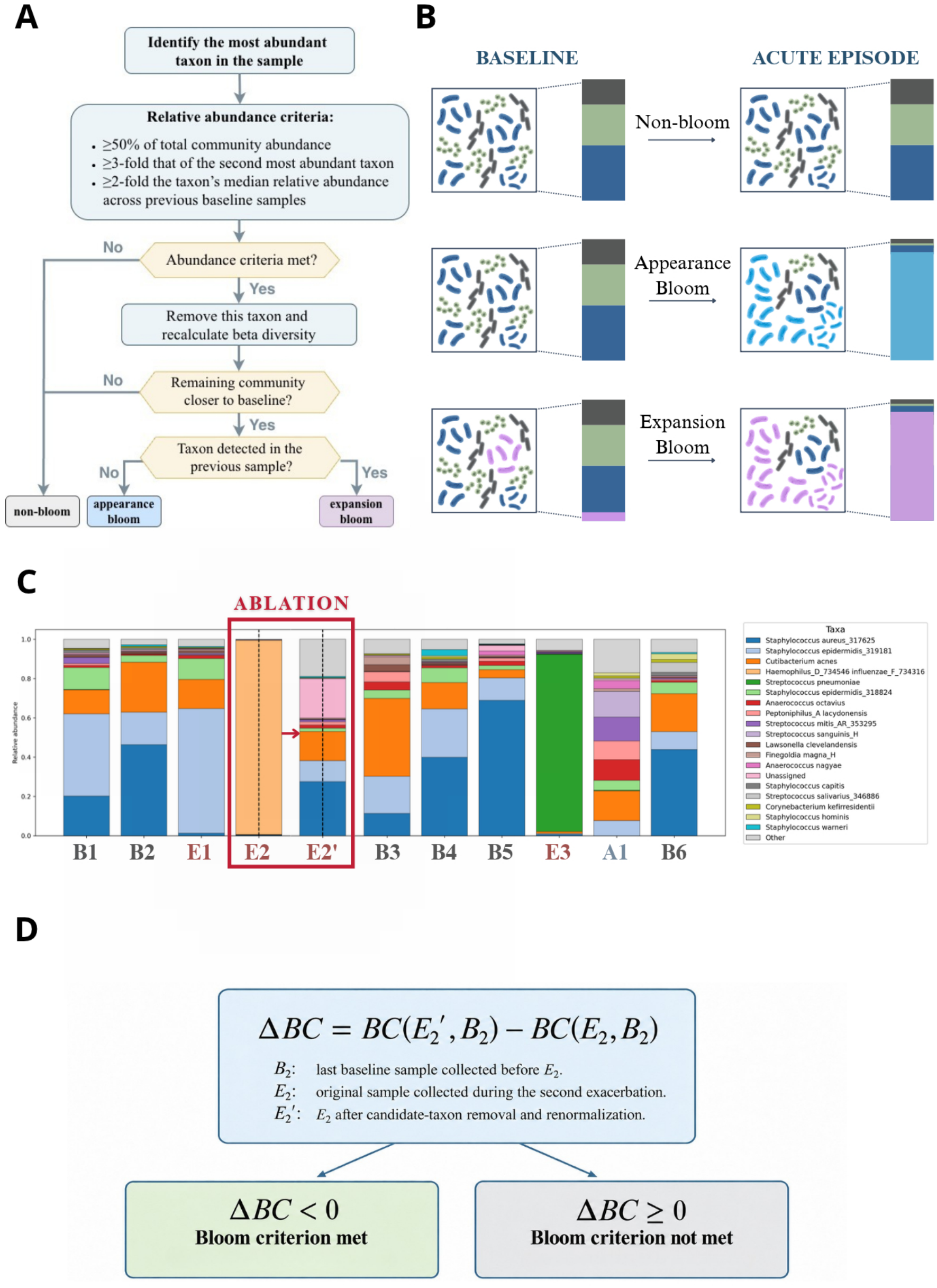
Identification and classification of microbial blooms. **(A)** Workflow for blooms identification **(B)** Schematic examples of a non-bloom, an appearance bloom, and an expansion bloom between baseline and an acute episode. **(C)** Example of longitudinal community composition and the effect of removing the candidate taxon from sample E2. E2′ represents the same sample after taxon removal and renormalization of the remaining community. Colours represent different taxa. **(D)** Calculation of the change in Bray-Curtis (BC) dissimilarity following ablation, where B2 is the most recent baseline sample preceding E2. A negative ΔBC indicates that the candidate met the ablation criterion.

### Microbiology of ARS

In the control group, most cases of ARS had the clinical picture of AVRS or “common cold”. Two patients presented with symptoms of bacterial infection (fever, purulent nasal discharge, worsening of symptoms and lack of improvement until antibiotics were introduced). Applying the predefined bloom criteria, we identified:

**(1) 4 ARS episodes with a pathogen bloom.** In each case, a single species dominated the microbial community, reaching a relative abundance of 80–99%. Two episodes were characterized by blooms of *Streptococcus pneumoniae* and both had clinical features consistent with acute bacterial rhinosinusitis. The remaining two blooms involved *Haemophilus influenzae* and *Moraxella catarrhalis*, although both patients had a clinical presentation consistent with viral ARS (according to EPOS 2020 criteria). Among the four blooms, three were ***appearance blooms*** involving *S. pneumoniae, H. influenzae,* and *M. catarrhalis*, respectively. One episode represented an ***expansion bloom***, in which *S. pneumoniae* had been detected in a previous sample at very low relative abundance (0.03%) before becoming dominant during ARS.
**(2) 11 ARS episodes without a pathogen bloom.** The remaining 11 ARS episodes did not fulfill the criteria for a bacterial bloom. Their microbial community composition remained comparable to the temporal variation observed between baseline samples. In all of these cases the clinical picture was characteristic of a viral infection.

Subsequently, we compared the results of sequencing with culture results. In both cases of clinically defined ABRS the dominant species detected by sequencing was *S. pneumoniae* and the same species was identified by culture. In one of these patients culture also showed *Enterococcus faecalis* and *Staphylococcus aureus*, the latter of which had also been identified in baseline samples from the same individual. Both participants with ABRS were treated with antibiotics and *S. pneumoniae* and *E. faecalis* were absent from subsequent samples. *S. aureus* was not detected directly after antibiotic treatment but reappeared at baseline after 3 months.

In the two ARS episodes with bacterial blooms but a clinical presentation consistent with viral infection, sequencing identified *M. catarrhalis* and *H. influenzae* as the dominant species, both of which were confirmed by culture. The participant with *H. influenzae* bloom had been an *S. aureus* carrier at baseline, and *S. aureus* was identified by culture alongside *H. influenzae* during ARS. Both infections resolved spontaneously without antibiotic therapy. *M. catarrhalis* and *H. influenzae* were absent from subsequent baseline samples, whereas *S. aureus* carriage persisted.

In ARS without a pathogen bloom most cultures showed coagulase-negative staphylococci. In two cases of ARS in *S. aureus* carriers, *S. aureus* was also cultured during ARS. In two participants *E. coli* was identified during ARS and was also identified in baseline samples obtained 2 and 6 months later, respectively.

Results are illustrated in Figure 4A-B and Table 2.

**Figure 4.**
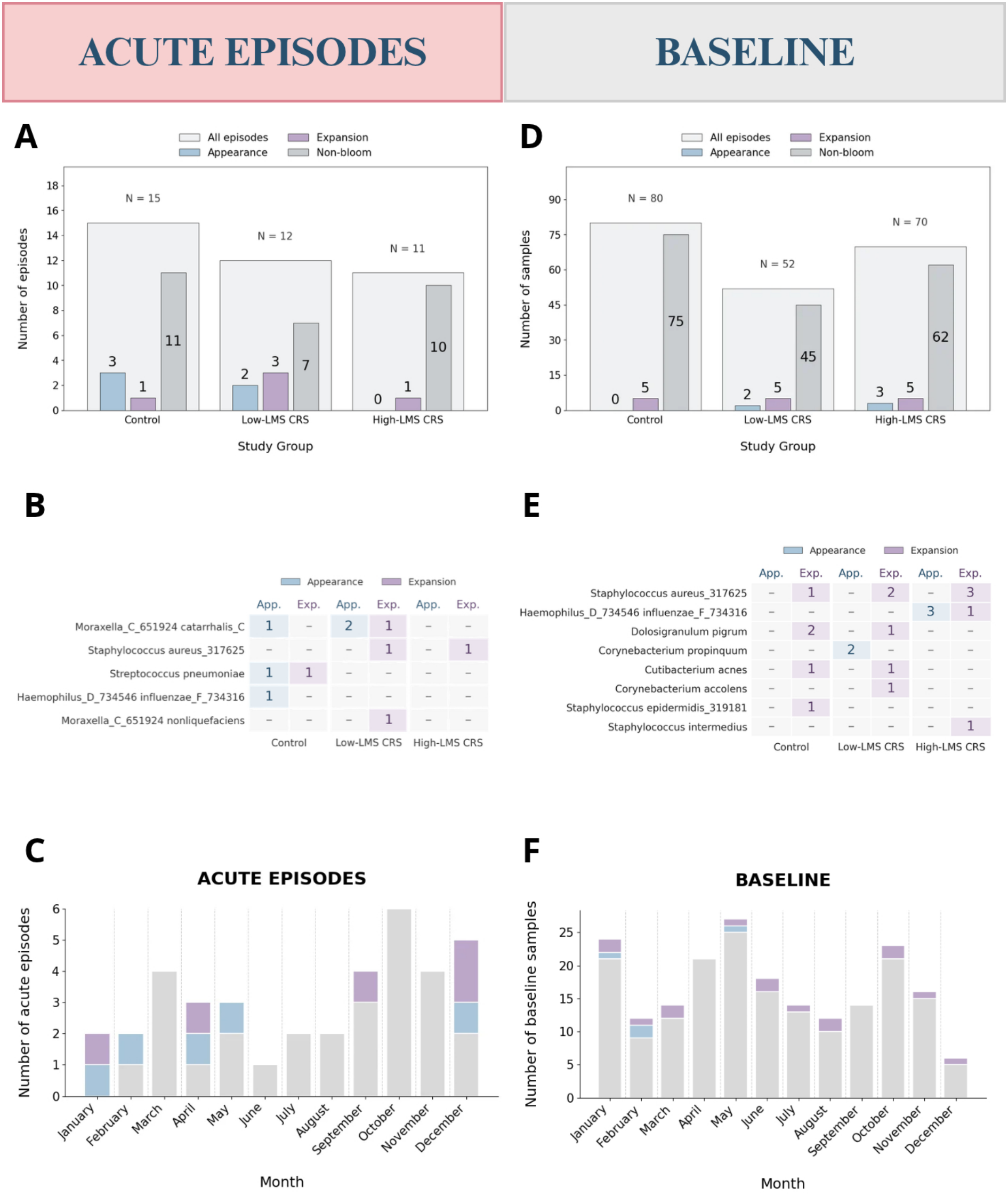
Distribution of bacterial blooms during acute episodes and at baseline. Blue, purple, and darker-grey bars indicate appearance, expansion, and non-bloom, respectively. **(A, D)** Numbers of acute episodes (A) and baseline samples (D) in the control, low-LMS CRS, and high-LMS CRS groups. Light-grey bars show the total number of episodes or samples. **(B, E)** Numbers of appearance and expansion events for individual taxa in each study group during acute episodes (B) and at baseline (E). Values in the cells indicate the corresponding counts. **(C, F)** Monthly distribution of acute episodes (C) and baseline samples (F), classified by bloom category.

**Table 2.** Bloom-associated taxa and bacterial culture results.

| **ID** | **Study group** | **Clinical status** | **Bloom type** | **Bloom taxon** | **Culture result** |
|---|---|---|---|---|---|
| P1031 | Control | acute episode | appearance | *Streptococcus pneumoniae* | *Streptococcus pneumoniae* |
| P1034 | Control | acute episode | expansion | *Streptococcus pneumoniae* | *Streptococcus pneumoniae*, *Enterococcus faecalis*, *Staphylococcus aureus* |
| P1034 | Control | acute episode | appearance | *Haemophilus*_D_734546 *influenzae*_F_734316 | *Staphylococcus aureus*, *Haemophilus influenzae* |
| P1052 | Control | acute episode | appearance | *Moraxella*_C_651924 *catarrhalis*_C | *Moraxella catarrhalis* |
| P1005 | Low-LMS CRS | acute episode | expansion | *Moraxella*_C_651924 *catarrhalis*_C | *Moraxella catarrhalis*, *Staphylococcus epidermidis* |
| P1016 | Low-LMS CRS | acute episode | appearance | *Moraxella*_C_651924 *catarrhalis*_C | *Staphylococcus aureus* |
| P1023 | Low-LMS CRS | acute episode | appearance | *Moraxella*_C_651924 *catarrhalis*_C | *Moraxella catarrhalis* |
| P1024 | Low-LMS CRS | acute episode | expansion | *Moraxella*_C_651924 *nonliquefaciens* | *Staphylococcus aureus* |
| P1047 | Low-LMS CRS | acute episode | expansion | *Staphylococcus aureus*_317625 | *Staphylococcus aureus* |
| P1025 | High-LMS CRS | acute episode | expansion | *Staphylococcus aureus*_317625 | *Staphylococcus aureus*, *Haemophilus influenzae* |
| P1030 | Control | baseline | expansion | *Staphylococcus aureus*_317625 | *Staphylococcus aureus* |
| P1031 | Control | baseline | expansion | *Dolosigranulum pigrum* | *Staphylococcus epidermidis* |
| P1033 | Control | baseline | expansion | *Staphylococcus epidermidis*_319181 | normal upper respiratory tract microbiota |
| P1036 | Control | baseline | expansion | *Dolosigranulum pigrum* | *Citrobacter koseri* |
| P1040 | Control | baseline | expansion | *Cutibacterium acnes* | Coagulase-negative *Staphylococcus* |
| P1005 | Low-LMS CRS | baseline | appearance | *Corynebacterium propinquum* | *Streptococcus* viridans group except *S. pneumoniae* |
| P1016 | Low-LMS CRS | baseline | expansion | *Staphylococcus aureus*_317625 | *Staphylococcus aureus* |
| P1024 | Low-LMS CRS | baseline | expansion | *Staphylococcus aureus*_317625 | *Staphylococcus aureus*, *Corynebacterium propinquum* |
| P1035 | Low-LMS CRS | baseline | expansion | *Corynebacterium accolens* | missing: not collected |
| P1042 | Low-LMS CRS | baseline | appearance | *Corynebacterium propinquum* | normal upper respiratory tract microbiota |
| P1042 | Low-LMS CRS | baseline | expansion | *Dolosigranulum pigrum* | *Corynebacterium propinquum* |
| P1054 | Low-LMS CRS | baseline | expansion | *Cutibacterium acnes* | *Staphylococcus epidermidis*, *Enterococcus faecalis* |
| P1012 | High-LMS CRS | baseline | appearance | *Haemophilus*_D_734546 *influenzae*_F_734316 | *Haemophilus influenzae*, *Staphylococcus aureus* |
| P1012 | High-LMS CRS | baseline | expansion | *Staphylococcus aureus*_317625 | *Staphylococcus aureus*, *Haemophilus influenzae* |
| P1025 | High-LMS CRS | baseline | appearance | *Haemophilus*_D_734546 *influenzae*_F_734316 | *Haemophilus influenzae*, *Streptococcus pneumoniae* |
| P1025 | High-LMS CRS | baseline | expansion | *Haemophilus*_D_734546 *influenzae*_F_734316 | *Staphylococcus aureus*, *Haemophilus influenzae* |
| P1028 | High-LMS CRS | baseline | expansion | *Staphylococcus intermedius* | *Staphylococcus aureus* |
| P1043 | High-LMS CRS | baseline | expansion | *Staphylococcus aureus*_317625 | *Staphylococcus aureus* |
| P1044 | High-LMS CRS | baseline | expansion | *Staphylococcus aureus*_317625 | *Staphylococcus aureus* |
| P1055 | High-LMS CRS | baseline | appearance | *Haemophilus*_D_734546 *influenzae*_F_734316 | *Staphylococcus aureus*, *Staphylococcus epidermidis* |

### Microbiology of AECRS

As there are currently no established guidelines for distinguishing bacterial from non-bacterial exacerbations of CRS, we aimed to identify “bacterial blooms” resembling those observed in acute bacterial rhinosinusitis. Applying the same predefined criteria to AECRS episodes, we identified:

**(1) 6 AECRS episodes with a pathogen bloom** In each case, a single species dominated the microbial community, reaching a relative abundance of 82–98%. There were 2 ***appearance blooms*** of *M. catarrhalis* and 4 ***expansion blooms*** involving: *M. catarrhalis* (1), *Moraxella nonliquefaciens* (1) and *S. aureus* (2). Moraxella was identified by culture in 2 out of 4 cases in which it bloomed according to sequencing. In the 2 remaining cases with Moraxella bloom, culture showed only *S. aureus* which had been previously detected in the same patients at baseline. In both cases with a *S. aureus* bloom detected by sequencing, the same species was identified by culture, with *H. influenzae* additionally detected by culture in one of them.
**(2) 17 AECRS episodes without a pathogen bloom** In the remaining 17 cases of AECRS, no bacterial bloom was detected. We did not find any clinical symptoms or endoscopic signs that differentiated AECRS with and without bacterial bloom detected by sequencing. In most cases, cultures yielded variable pathogens (*S. aureus* in 8 patients, *S. pneumoniae*, *H. influenzae*, *Pseudomonas aeruginosa*, *Klebsiella oxytoca*, *Klebsiella pneumoniae*, and *Proteus mirabilis*). Only nonpathogenic bacteria were isolated in 4 cases (*S. epidermidis*, viridans group streptococci). In 13 episodes, the same species had previously been identified in culture in the same individuals at baseline. In particular, *S. aureus* isolated during AECRS was already present before the exacerbation in 6 out of 8 patients. In only 5 episodes, the taxa identified during AECRS (*S. aureus*, *P. aeruginosa*, *K. oxytoca*, viridans group streptococci) had not been detected in previous samples from the same individuals.

Results are illustrated in Figure 4A-B and Table 2. A comparison of beta-diversity distances between samples obtained before, during, and after an acute sinonasal episode are presented in Supplementary Note 12 and Supplementary Figure 10.

### Asymptomatic bacterial blooms

Analysis of samples obtained at baseline showed that 20 of 202 baseline samples met the criteria for a bacterial bloom, as defined above, without an associated worsening of symptoms. In the control group, there were 5 asymptomatic blooms. Four involved nonpathogenic species (*S. epidermidis, C. acnes,* and *Dolosigranulum pigrum*), and one involved *S. aureus*. In the low-LMS CRS group, there were 7 asymptomatic blooms, and the distribution was similar: 6 involved nonpathogenic species (*C. accolens, Corynebacterium propinquum, C. acnes,* and *D. pigrum*), while one involved *S. aureus*. In the high-LMS CRS group, there were 8 asymptomatic blooms, and all involved potentially pathogenic species (*H. influenzae*, *S. aureus, Staphylococcus intermedius*). Results are illustrated in Figure 4D-E.

### Seasonal patterns of acute sinonasal episodes and bacterial blooms

Acute sinonasal episodes were most frequent in autumn and least frequent in summer. However, episodes associated with bacterial blooms (potentially representing acute bacterial sinusitis) were observed only between December and May, whereas only one episode with a bacterial bloom was detected between June and November. In contrast, asymptomatic bacterial blooms did not show a clear seasonal pattern and were distributed relatively evenly throughout the year (Figure 4C and 4F).

## Discussion

This study provides unprecedented insight into the dynamics of the sinonasal microbiome at baseline and during acute sinonasal episodes (ARS and AECRS). Most previous sequencing-based studies investigating the microbiology of ARS and AECRS have relied on samples collected exclusively during episodes of symptom exacerbation, and sometimes following antibiotic treatment, without obtaining baseline samples from the same patients prior to exacerbation, or compared subjects with AECRS with other CRS patients without exacerbations[41–44]. However, the sinonasal microbiome is known to differ significantly between individuals[45–48], and potential pathogens may colonize the sinonasal cavity even during clinically stable periods. Therefore, a sample obtained during an exacerbation cannot determine whether the observed microbial composition or presence of pathogens is specifically associated with the acute episode or instead reflects the individual’s baseline microbiome.

The longitudinal, prospective design of our study enabled us to compare samples obtained during acute sinonasal episodes with samples collected before and after the episode from the same individuals. As a result, we were able to distinguish two distinct patterns of microbiome dynamics during acute episodes: those associated with bacterial blooms and those occurring without significant changes in the microbiome composition. We defined a bloom as a sudden increase in the relative abundance of one species compared to the patient’s previous samples and established the method that differentiated a bloom from random shifts observed at baseline.

We hypothesized that a bacterial bloom reflects a bacterial etiology of acute symptoms, whereas the absence of a bloom is associated with non-bacterial acute episodes. This hypothesis is supported by the following findings in control participants with ARS:

1. Episodes of clinically defined bacterial ARS were associated with blooms of *S. pneumoniae*, a well-established pathogen in acute bacterial sinusitis.
2. Blooms of two other pathogens commonly associated with ABRS, *H. influenzae* and *M. catarrhalis*, were observed in patients with ARS in our cohort; however, these episodes were characterised by milder symptoms that did not fully meet the clinical criteria for ABRS. These episodes may therefore have been bacterial in origin, yet they resolved without antibiotic treatment.
3. Blooms of *S. pneumoniae*, *H. influenzae*, and *M. catarrhalis* in patients with ARS were associated with recovery of the same pathogens by culture.
4. After ablation of the bloom taxon, the remaining microbiome composition was closer to baseline, suggesting that the increase in its relative abundance was superimposed on the background of the patient’s preexisting microbiota.
5. Clinical improvement was associated with resolution of the bacterial bloom and a return of microbiome composition toward baseline.
6. All episodes of ARS without a bacterial bloom met the clinical criteria for viral ARS.
7. Bacteria cultured during episodes of ARS without bacterial blooms were either species generally considered nonpathogenic (coagulase-negative staphylococci) or potential pathogens that also colonized the same individuals during asymptomatic periods.

To our knowledge, a bloom of a pathogenic taxon associated with ABRS has previously been described only once, by Wagner-Mackenzie *et al.*, who observed an expansion of *H. influenzae* in a single case of ABRS[49]. Therefore, our observations provide novel insights into the pathogenesis of ARS and AECRS.

Our results provide important clues for the interpretation of culture results in patients with ARS. Some ARS episodes were “microbiologically bacterial,” with a pathogen bloom detected by sequencing and the same pathogen recovered in culture, yet they met the EPOS 2020 clinical criteria for viral or post-viral ARS and resolved without antibiotic treatment. This observation indicates that clinical presentation, rather than microbiological findings alone, should guide treatment decisions.

Moreover, in our study, *S. aureus* detected in culture during ARS did not appear to be an etiological factor but rather a component of the patient’s pre-existing baseline microbiota. Sequencing showed that blooms occurring during infections in control subjects were caused by taxa typically associated with ABRS (*S. pneumoniae, M. catarrhalis,* and *H. influenzae*), whereas the relative abundance of *S. aureus* remained very low. Nevertheless, *S. aureus* was overrepresented in culture, likely because standard culture conditions favor its growth. These findings suggest that *S. aureus* may not play a major etiological role in acute sinus infections, even when recovered in culture. Therefore, when antibiotic therapy for ARS is indicated, it should primarily target the classical bacterial pathogens associated with ARS rather than *S. aureus* specifically.

Unlike ARS, there are no established guidelines for distinguishing bacterial from non-bacterial AECRS. Neither clinical symptoms nor culture results reliably indicate whether antibiotic therapy is warranted in a given case. In particular, identification of a pathogen in culture does not establish its causative role in symptom exacerbation, as the same pathogens are frequently present in patients with CRS at baseline. Nevertheless, many cases of AECRS are treated with antibiotics, despite the prevailing view that AECRS may have a heterogeneous and not exclusively bacterial etiology. Therefore, a method for identifying episodes potentially associated with bacterial infection is urgently needed to help reduce antibiotic overuse in AECRS.

In our cohort, only 6 out of 23 episodes of AECRS were associated with bacterial blooms that fulfilled the bloom criteria derived from the analysis of ARS. Assuming that a bacterial bloom is indicative of bacterial etiology of the symptoms worsening, our findings suggest that most AECRS episodes may not be primarily bacterial and therefore may not require antibiotic treatment.

Sequencing results also provide important context for the interpretation of conventional culture, which yielded *S. aureus* in 11 of 23 AECRS cases. In only two cases did the detection of *S. aureus* in culture coincide with a bloom of the same species on sequencing. In two other cases, the blooms were caused by *Moraxella* spp., which was not detected in culture, whereas no bacterial bloom was observed in the remaining eight cases. In most episodes, *S. aureus* cultured during AECRS had already been identified in the same patients as part of their baseline microbiota, and its relative abundance on sequencing was very low.

In several patients with CRS, culture identified various pathogens during exacerbations without bacterial blooms, including *S. pneumoniae*, *P. aeruginosa*, *K. oxytoca*, *K. pneumoniae*, and *P. mirabilis*. However, none of these species showed a concomitant bloom on sequencing, providing no evidence in our dataset that they were directly responsible for the exacerbation. Moreover, in the majority of cases, the same species had also been cultured from the same individuals at baseline, indicating long-term carriage.

These results indicate that attributing an etiological role to a pathogen cultured during AECRS requires caution. Several previous studies on the etiology of AECRS, including our own earlier work[50,51], have reported culture findings obtained during exacerbations and interpreted the isolated species as likely etiological agents and potential targets for antibiotic therapy. The bacterial species most frequently identified during AECRS included *S. aureus*, *P. aeruginosa*, *H. influenzae*, *S. pneumoniae*, coagulase-negative staphylococci, and Enterobacteriaceae[52,53]. Our findings suggest that the potential role of cultured pathogens in AECRS should be reconsidered in the context of sequencing data and information on the patient’s pre-exacerbation baseline microbiota. Identification of potentially pathogenic bacteria in culture does not necessarily establish a bacterial etiology of an AECRS episode. In particular, the etiological importance of *S. aureus* may currently be overestimated. Some episodes attributed to *S. aureus* on the basis of culture findings may instead be associated with classical ABRS pathogens, including *Moraxella* spp., viruses or other triggers.

Implementation of long-read amplicon (e.g. ONT 16S rRNA) sequencing could potentially aid decision making regarding antibiotic treatment in AECRS as neither clinical symptoms, endoscopic findings, nor conventional culture results reliably distinguish between bacterial and non-bacterial episodes. Our results suggest that most AECRS episodes may not have bacterial etiology and may not require antibiotics. Therefore, a reliable method of differentiation between bacterial and non-bacterial AECRS could significantly limit antibiotic overuse. Cunningham-Oakes *et al.* showed that clinical metagenomics can be successfully integrated into routine diagnostics of various infections and meaningfully influence antimicrobial stewardship[54]. The optimised ONT 16S workflow they described influenced clinical decisions in 56.2% of cases. In light of our findings, detection of a bacterial bloom using a rapid ONT 16S assay during an AECRS episode could provide additional microbiological support for decisions regarding antibiotic therapy.

However, identification of a bloom is possible only in the context of pre-exacerbation results so this method requires baseline sampling in patients with CRS during routine visits. Our data showed that marked dominance of one species in the microbiome can be a patient’s baseline characteristics so it is not possible to identify a bloom in a single sample obtained during an exacerbation only by examination of the relative abundance of pathogenic species.

It is also important to note that a bloom not associated with clinical symptoms of exacerbation is not an indication for antibiotic treatment, because transient asymptomatic blooms of pathogenic or nonpathogenic species occurred also at baseline both in healthy participants and patients with CRS and resolved without any therapeutic interventions.

The hypothesis that a bacterial bloom in sequencing is indicative of a bacterial infection requires confirmation in larger study groups. Subsequently, a clinical trial would be necessary to compare the effectiveness of treatment protocols with and without antibiotics for AECRS without bacterial bloom in sequencing. We expect that in the subgroup of patients AECRS patients without a bloom antibiotics do not improve treatment results and should be contraindicated.

Several features distinguish our study from previous research in the field and contribute to a broader understanding of the sinonasal microbiome:

1. Long-read sequencing (species-level identification of bacteria). To our knowledge, this is the largest study of the sinonasal microbiome using third-generation sequencing. It is increasingly recognized that the sinus microbiome should be studied at the species level[55], particularly to distinguish between taxa belonging to the same genus but differing markedly in their clinical significance, such as *S. aureus* and *S. epidermidis*.
2. Longitudinal design. Multiple-time-point studies of the sinonasal microbiome are scarce, but recent evidence suggests that microbial communities in the sinuses are not stable over time and that single-time-point cross-sectional data may provide only a limited snapshot of this temporal variability[56].
3. Inclusion of “low-LMS CRS” patients. Many previous studies included only patients undergoing surgery for CRS, thereby focusing on cases refractory to medical treatment and characterized by extensive sinus opacification. However, a substantial subgroup of patients with CRS has less severe disease, with symptoms consistent with CRS but only minimal sinus opacification on imaging, placing them near the threshold of current diagnostic criteria. The microbiome of this subgroup remains understudied. We believe that including patients with less severe disease allows our cohort to better reflect the real-world spectrum of CRS severity.

Our findings should be interpreted in light of several limitations. ARS and AECRS episodes occur unpredictably and were relatively infrequent during the study period; therefore, the number of episodes captured was relatively small, which may limit the generalisability of our results. Some episodes may have been missed because participants failed to report them. During the observation period, participants received heterogeneous treatments, including antibiotics prescribed according to clinical indications, and the observational design of the study did not allow for standardisation of treatment protocols. Some healthy volunteers were healthcare professionals (as indicated in the study metadata), which may have influenced their microbiome composition.

We plan to continue this study to capture additional acute sinonasal episodes associated with bacterial blooms. These episodes are rare and it is difficult to predict in advance whether or when a participant will experience one during the study. A larger dataset could help identify the species most frequently involved in blooms. If sufficient data become available, machine learning approaches could be used to identify such patterns in both microbiome and clinical data. These approaches might help predict whether an episode is associated with a bloom using a single sample during an acute episode, potentially reducing reliance on individual baseline samples. Future studies using metatranscriptomic or metabolomic analyses could also investigate whether episodes without a bloom show distinct patterns of microbial functional profiles compared with bloom-associated episodes or baseline samples. Additionally, investigating interactions between the host and the microbiome could help provide insight into their contribution to worsening symptoms in acute episodes with and without bacterial blooms.

In conclusion, our results demonstrated two patterns of microbiome dynamics during ARS and AECRS: with and without blooms of potentially pathogenic bacteria. Analysis of the clinical and microbiological characteristics of ARS episodes suggested that bacterial blooms may be indicative of bacterial etiology. Only a minority of AECRS episodes were associated with bacterial blooms, which may suggest a non-bacterial etiology in the remaining episodes. In some patients, particularly *S. aureus* carriers, culture did not identify the blooming species, but rather overrepresented *S. aureus* relative to sequencing results. If validated in larger cohorts, our sequencing-based method for identifying bacterial blooms may support more personalized antibiotic treatment decisions in patients with AECRS, thereby contributing to antibiotic stewardship and reducing unnecessary antibiotic use.

## Data Availability

The dataset supporting the conclusions of this article is available in the European Nucleotide Archive (ENA) under study accession PRJEB131768. The deposited reads correspond to the data used as input to the PRONAME pipeline (see Methods). All analysis scripts used in this study are openly available on GitHub (https://github.com/Tomasz-Lab/Longitudinal-analysis-of-sinonasal-microbiome).

## Contributors

JS designed and coordinated the study, acquired funding, enrolled participants, performed endoscopic examinations, and collected samples and clinical metadata, participated in data analysis and interpretation and contributed to writing the manuscript.

SB and TK performed the bioinformatics analyses, participated in data interpretation, contributed to writing the initial manuscript, and prepared figures for the manuscript.

AOJ and MF performed bacterial identification in culture and antibiotic susceptibility testing, participated in data interpretation, and contributed to writing the methods section of the initial manuscript.

MB performed endoscopic examinations, participated in the collection of samples and clinical metadata, and critically revised the manuscript.

All authors have read and approved the final version of the manuscript.

## Declaration of interests

Joanna Szaleniec received speaker fees from Bionorica and PolskiLek.

The authors used an AI language model (ChatGPT, OpenAI; Claude, Anthropic) to assist in language editing. All content was critically reviewed, and the authors take full responsibility for the final manuscript.

## Acknowledgements

This research was funded by the National Science Centre, Poland, grant number 2023/51/D/NZ5/01206. S.B. and T.K. are funded by the project of the Minister of Science and Higher Education "Support for the activity of Centers of Excellence established in Poland under Horizon 2020" on the basis of the contract number MEiN/2023/DIR/3796.

