## Supplementary Information for "Longitudinal sinonasal microbiome profiling for identification of bacterial acute exacerbations of chronic rhinosinusitis"

Joanna Szaleniec*, Sylwia Bożek, Aldona Olechowska-Jarząb, Małgorzata Foryś, Marta Biel, Tomasz Kosciolek

*Corresponding author: joanna.szaleniec@uj.edu.pl

**Supplementary Note 10: Sinonasal core microbiome** ... **23**

- Supplementary Figure 10. Relative abundance and participant-level prevalence of core taxa across study groups ... 23

**Supplementary Note 11: The most prevalent and abundant taxa** ... **24**

- Supplementary Table 7. Summary of the 20 most abundant and prevalent taxa identified in baseline samples from the control group ... 24
- Supplementary Table 8. Summary of the 20 most abundant and prevalent taxa identified in baseline samples from the Low-LMS CRS group ... 25
- Supplementary Table 9. Summary of the 20 most abundant and prevalent taxa identified in baseline samples from the High-LMS CRS group ... 26

**Supplementary Note 12: Beta diversity in bloom and non-bloom episodes** ... **27**

- Supplementary Table 10. Within-participant beta diversity according to bloom status ... 28

### **Supplementary Note 1:** Intervals between baseline sinonasal microbiome samples

**Supplementary Table 1.** Intervals between baseline visits for each participant. Individual intervals are reported in days, together with the minimum, median, and maximum interval and the total number of intervals per participant.

| host_subject_id | days_between_baseline_visits | min_days | median_days | max_days | n_intervals |
|---|---|---|---|---|---|
| P1001 | [87, 129, 98] | 87 | 98.0 | 129 | 3 |
| P1002 | [103, 79, 107] | 79 | 103.0 | 107 | 3 |
| P1003 | [109, 90, 85, 328] | 85 | 99.5 | 328 | 4 |
| P1004 | [77, 82, 98] | 77 | 82.0 | 98 | 3 |
| P1005 | [117, 217] | 117 | 167.0 | 217 | 2 |
| P1006 | [74, 110, 71] | 71 | 74.0 | 110 | 3 |
| P1007 | [91, 105, 91] | 91 | 91.0 | 105 | 3 |
| P1008 | [111, 97, 112] | 97 | 111.0 | 112 | 3 |
| P1009 | [113, 83, 177, 224] | 83 | 145.0 | 224 | 4 |
| P1010 | [84, 98, 91] | 84 | 91.0 | 98 | 3 |
| P1011 | [77, 84, 118, 140] | 77 | 101.0 | 140 | 4 |
| P1012 | [92, 112, 101] | 92 | 101.0 | 112 | 3 |
| P1013 | [146, 119, 84] | 84 | 119.0 | 146 | 3 |
| P1014 | [76, 101, 93] | 76 | 93.0 | 101 | 3 |
| P1015 | [83, 113, 105, 73, 102, 336] | 73 | 103.5 | 336 | 6 |
| P1016 | [84, 107, 104] | 84 | 104.0 | 107 | 3 |
| P1017 | [83, 113, 105, 73, 102] | 73 | 102.0 | 113 | 5 |
| P1018 | [105, 91, 137] | 91 | 105.0 | 137 | 3 |
| P1019 | [95, 212, 88, 140] | 88 | 117.5 | 212 | 4 |
| P1020 | [219, 98] | 98 | 158.5 | 219 | 2 |
| P1021 | [146, 74, 131] | 74 | 131.0 | 146 | 3 |
| P1022 | [98, 92] | 92 | 95.0 | 98 | 2 |
| P1023 | [213, 224] | 213 | 218.5 | 224 | 2 |
| P1024 | [184, 74, 150, 125, 34] | 34 | 125.0 | 184 | 5 |
| P1025 | [98, 92, 297] | 92 | 98.0 | 297 | 3 |
| P1026 | [118, 182] | 118 | 150.0 | 182 | 2 |
| P1027 | [92, 262, 147] | 92 | 147.0 | 262 | 3 |
| P1028 | [78, 98, 311, 567] | 78 | 204.5 | 567 | 4 |
| P1029 | [129, 142] | 129 | 135.5 | 142 | 2 |
| P1030 | [114, 77, 245] | 77 | 114.0 | 245 | 3 |
| P1031 | [100, 105, 77, 246] | 77 | 102.5 | 246 | 4 |
| P1032 | [144, 90, 176] | 90 | 144.0 | 176 | 3 |
| P1033 | [72, 88, 266, 119] | 72 | 103.5 | 266 | 4 |
| P1034 | [113, 252, 140, 156] | 113 | 148.0 | 252 | 4 |
| P1035 | [75, 194] | 75 | 134.5 | 194 | 2 |
| P1036 | [89, 98, 184] | 89 | 98.0 | 184 | 3 |
| P1037 | [287, 106, 165, 91] | 91 | 135.5 | 287 | 4 |
| P1038 | [316, 82] | 82 | 199.0 | 316 | 2 |
| P1039 | [299, 112, 119] | 112 | 119.0 | 299 | 3 |
| P1040 | [82, 91, 126] | 82 | 91.0 | 126 | 3 |
| P1041 | [182, 100, 107, 141] | 100 | 124.0 | 182 | 4 |
| P1042 | [119, 91, 105] | 91 | 105.0 | 119 | 3 |
| P1043 | [98, 92, 73, 91, 91] | 73 | 91.0 | 98 | 5 |
| P1044 | [106, 164, 91] | 91 | 106.0 | 164 | 3 |

| | | | | | |
|---|---|---|---|---|---|
| P1045 | [105, 108, 196, 189] | 105 | 148.5 | 196 | 4 |
| P1046 | [168, 285, 109] | 109 | 168.0 | 285 | 3 |
| P1047 | [218, 57] | 57 | 137.5 | 218 | 2 |
| P1048 | [91, 126] | 91 | 108.5 | 126 | 2 |
| P1049 | [114, 89, 91] | 89 | 91.0 | 114 | 3 |
| P1050 | [105, 126, 98] | 98 | 105.0 | 126 | 3 |
| P1051 | [91, 105, 244] | 91 | 105.0 | 244 | 3 |
| P1052 | [215, 118, 108] | 108 | 118.0 | 215 | 3 |
| P1053 | [104, 86, 96] | 86 | 96.0 | 104 | 3 |
| P1054 | [82, 188, 118] | 82 | 118.0 | 188 | 3 |
| P1055 | [130, 133, 108, 118] | 108 | 124.0 | 133 | 4 |
| P1056 | [111, 205, 282] | 111 | 205.0 | 282 | 3 |

### **Supplementary Note 2:** Negative and positive controls

The qualitative microbial standard obtained 48,181 reads. There were nine bacterial strains but we expected eight bacterial species comprised *Staphylococcus aureus, Streptococcus pneumoniae, Escherichia coli, Klebsiella aerogenes, Klebsiella oxytoca, Pseudomonas aeruginosa, Proteus mirabilis* and *Morganella morganii*. All bacterial species included in the standard were detected, together accounting for 75.83% of reads. *Staphylococcus aureus* was the most abundant expected species (30.62%). The remaining 24.17% of reads comprised unassigned reads and additional taxonomic assignments. Unassigned reads accounted for 13.90% of the total, while the most abundant additional assignments were *Klebsiella michiganensis* (6.77%) and *Klebsiella spallanzanii* (1.21%). The taxonomic profile is presented in Supplementary Figure 2.

The sampling and sequencing negative controls contained 324 and 526 reads, respectively (Supplementary Figure 3). The **sampling** control was dominated by *Bradyrhizobium mercan*tei (33.3%), followed by *Staphylococcus epidermidis* (17.0%) and *Cutibacterium acne* (7.1%). In the **sequencing** control, two taxonomic assignments to *S. epidermidis* accounted for 20.2% and 18.6% of reads (38.8% combined), followed by *C. acnes* (17.5%) and *S. aureus* (13.5%).

**Supplementary Figure 1.** Taxonomic profile of the positive control.

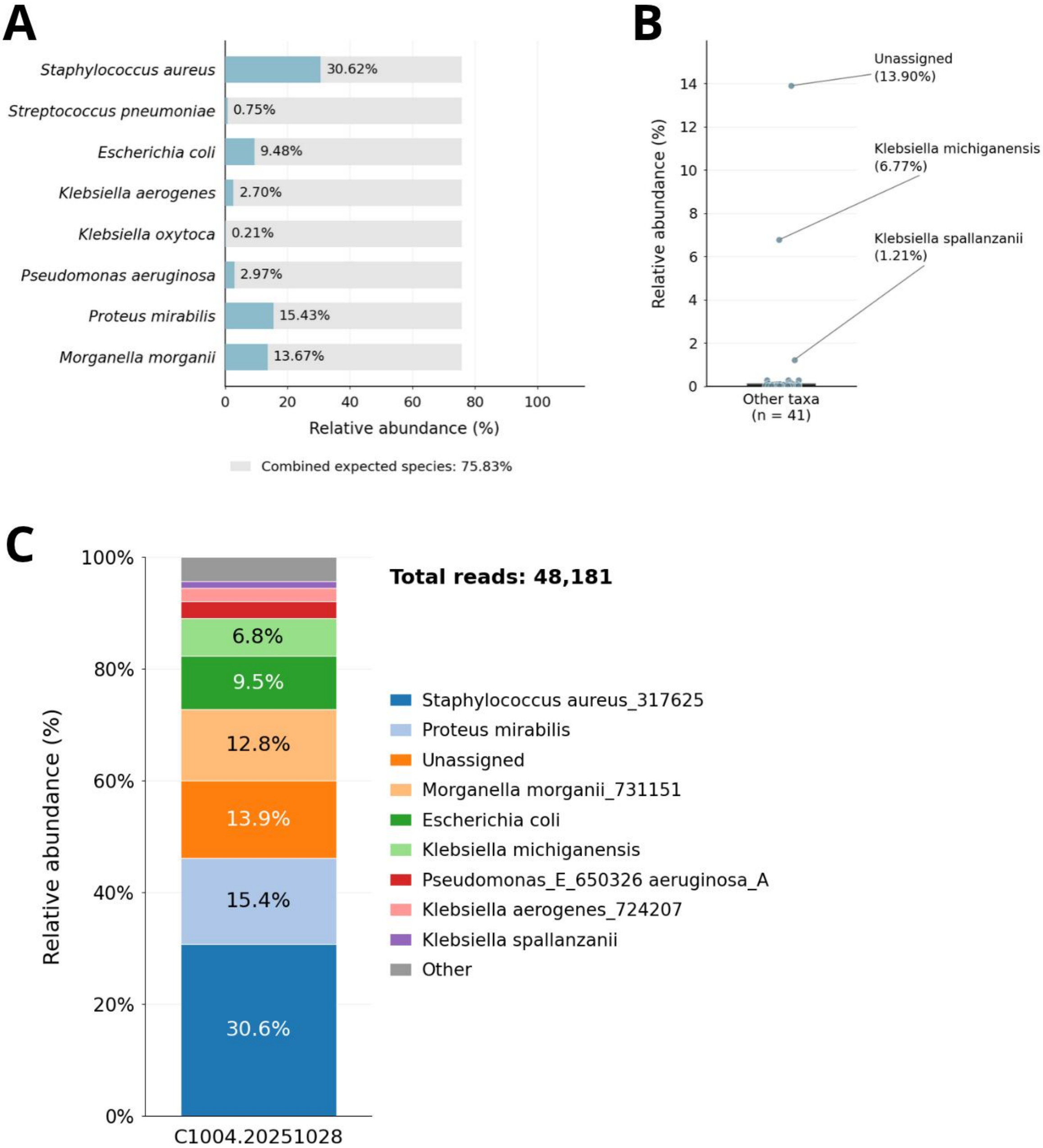

**(A)** Relative abundances of the expected bacterial species. Blue bars indicate individual species abundances, and gray background bars indicate their combined relative abundance (75.83%). **(B)** Distribution of relative abundances across the remaining other detected taxa (n = 41), including the unassigned reads. Points represent individual taxa; the three most abundant are annotated. **(C)** Relative abundance profile of the positive control (48,181 reads). The nine most abundant taxonomic assignments are displayed individually, and the remaining assignments are grouped as “Other.”

**Supplementary Figure 2.** Taxonomic profile of the negative controls.

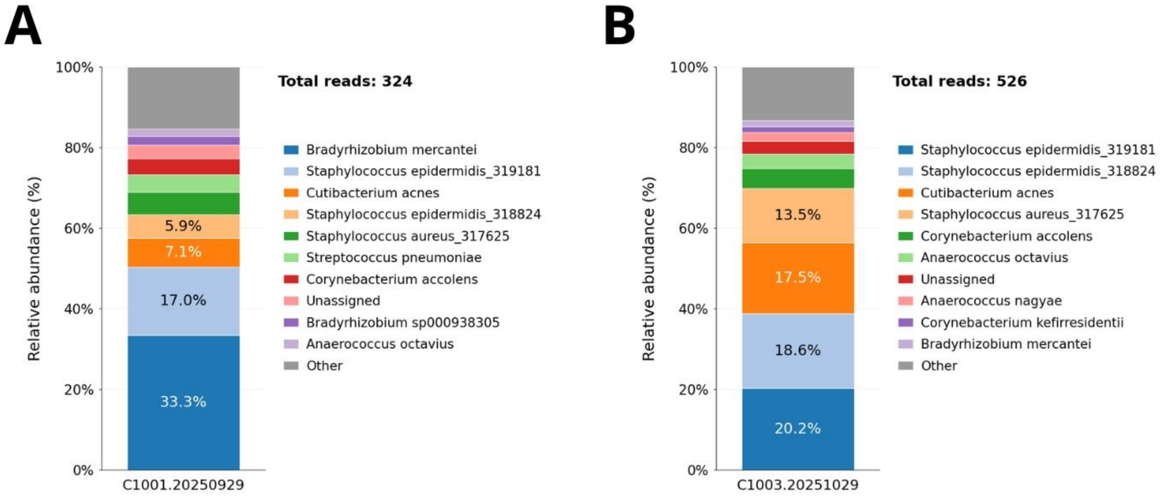

**(A)** Relative abundance profile of the sampling negative control (324 reads). **(B)** Relative abundance profile of the sequencing negative control (526 reads).

### **Supplementary Note 3:** Assessment of host-read removal

The inclusion of a host-read removal step in the PRONAME pipeline was inspired by Earl *et al.* (2018)[1], who excluded reads mapping to the human genome during full-length 16S rRNA gene analysis of samples from sinonasal microbiome. In our implementation, reads were aligned to the human reference genome GRCh38 using minimap2, and reads aligning with MAPQ >10 were excluded before taxonomic analysis.

The positive control consisted of a mixture of bacterial isolates rather than human-derived material. Therefore, no human reads were expected. This control was used to assess potential unintended removal of bacterial reads during host removal. The proportion of reads retained as nonhuman was 99.96% before and exceeded 99.99% after the filtering steps in the PRONAME pipeline (Supplementary Figure 1).

**Supplementary Figure 3.** Proportion of reads retained as nonhuman before and after filtering steps in PRONAME pipeline.

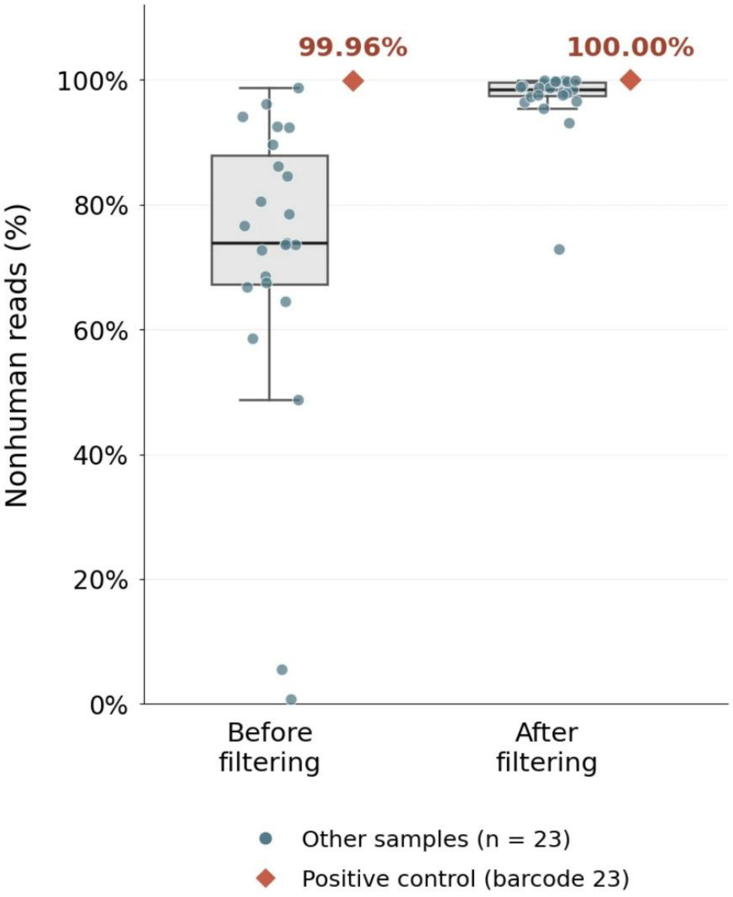

Percentages were calculated relative to the total number of reads at the corresponding preprocessing stage. Blue points represent individual samples other than the positive control (n = 23), and red diamonds indicate the bacterial positive control (barcode 23).

### **Supplementary Note 4:** PRONAME parameters

**Supplementary Table 2.** PRONAME v2.1.2; architecture: amd64, proname_import

| Parameter | Value |
| --- | --- |
| --inputpath | RawData |
| --threads | 32 |
| --duplex | No (but we checked if we have duplex) |
| --trimadapters | No |
| --sequencingkit | not used |
| --trimprimers | No |
| --fwdprimer | not used |
| --revprimer | not used |
| --nocounting | No |
| --plotformat | png |
| --noscatterplot | No |
| --version | No |
| --verbose | No |
| --help | No |

**Supplementary Table 3.** PRONAME v2.1.2; architecture: amd64, proname_filter

| Parameter | Value |
| --- | --- |
| --datatype | simplex |
| --filtminlen | 800 |
| --filtmaxlen | 1700 (We initially set this parameter to 1800, but after evaluating the quality score and read length plots, we decided to change it to 1700, due to large cluster of reads that we think believe are chimeric) |
| --filtminqual | 15 |
| --threads | 32 |
| --inputpath | RawData |
| --deletefiles | No |
| --nocounting | No |
| --plotformat | png |
| --noscatterplot | No |
| --version | No |
| --verbose | No |
| --help | No |

**Supplementary Table 4.** PRONAME v2.1.2; architecture: amd64, proname_refine

| Parameter | Value |
| --- | --- |
| --clusterid | 0.97 |
| --clusteringmethod | vsearch |
| --clusterthreads | 32 |
| --inputpath | RawData |
| --subsampledreads | 300 |
| --medakabatchsize | 1000 |
| --medakathreads | 32 |
| --medakamodel | 1041_e82_400bps_hac_v4.3.0 |
| --chimeramethod | ref |
| --chimeradb | /opt/db/Greengenes2_full16S/Greengenes2_seqs.fasta |
| --qiime2import | Yes |
| --deletefiles | No |
| --version | No |
| --verbose | No |
| --help | No |

**Supplementary Table 5.** PRONAME v2.1.2; architecture: amd64, proname_taxonomy

| Parameter | Value |
| --- | --- |
| --qseqs | rep_seqs.qza |
| --qtable | rep_table.qza |
| --db | /opt/db/Greengenes2_full16S/Greengenes2_seqs.fasta |
| --reftax | /opt/db/Greengenes2_full16S/Greengenes2_taxonomy.tsv |
| --evalue | 0.001 |
| --percid | 0.97 |
| --qcover | 80 |
| --threads | 32 |
| --metadata | sample_metadata.tsv |
| --assay | **091_JS:**<br>1) pool1_proname_Greengenes2_pf70_pe40_800_1700_c97_b97_HCR<br>2) pool2_proname_Greengenes2_pf70_pe40_800_1700_c97_b97_HCR<br>3) pool3_proname_Greengenes2_pf70_pe40_800_1700_c97_b97_HCR<br>4) pool4_proname_Greengenes2_pf70_pe40_800_1700_c97_b97_HCR<br>**108_JS:**<br>5) pool5_proname_Greengenes2_800_1700_c97_b97_HCR<br>6) pool6_proname_Greengenes2_800_1700_c97_b97_HCR<br>7) pool7_proname_Greengenes2_800_1700_c97_b97_HCR<br>8) pool8_proname_Greengenes2_800_1700_c97_b97_HCR<br>9) pool9_proname_Greengenes2_800_1700_c97_b97_HCR<br>10) pool10_proname_Greengenes2_800_1700_c97_b97_HCR<br>11) pool11_proname_Greengenes2_800_1700_c97_b97_HCR<br>12) pool12_proname_Greengenes2_800_1700_c97_b97_HCR<br>13) pool13_proname_Greengenes2_800_1700_c97_b97_HCR<br>14) pool14_proname_Greengenes2_800_1700_c97_b97_HCR |
| --phyloseq | No |
| --version | No |
| --verbose | No |
| --help | No |

### **Supplementary Note 5:** Alpha rarefaction curve and datasets

**Supplementary Figure 4.** Shannon diversity rarefaction curves and sample retention across sequencing depth thresholds.

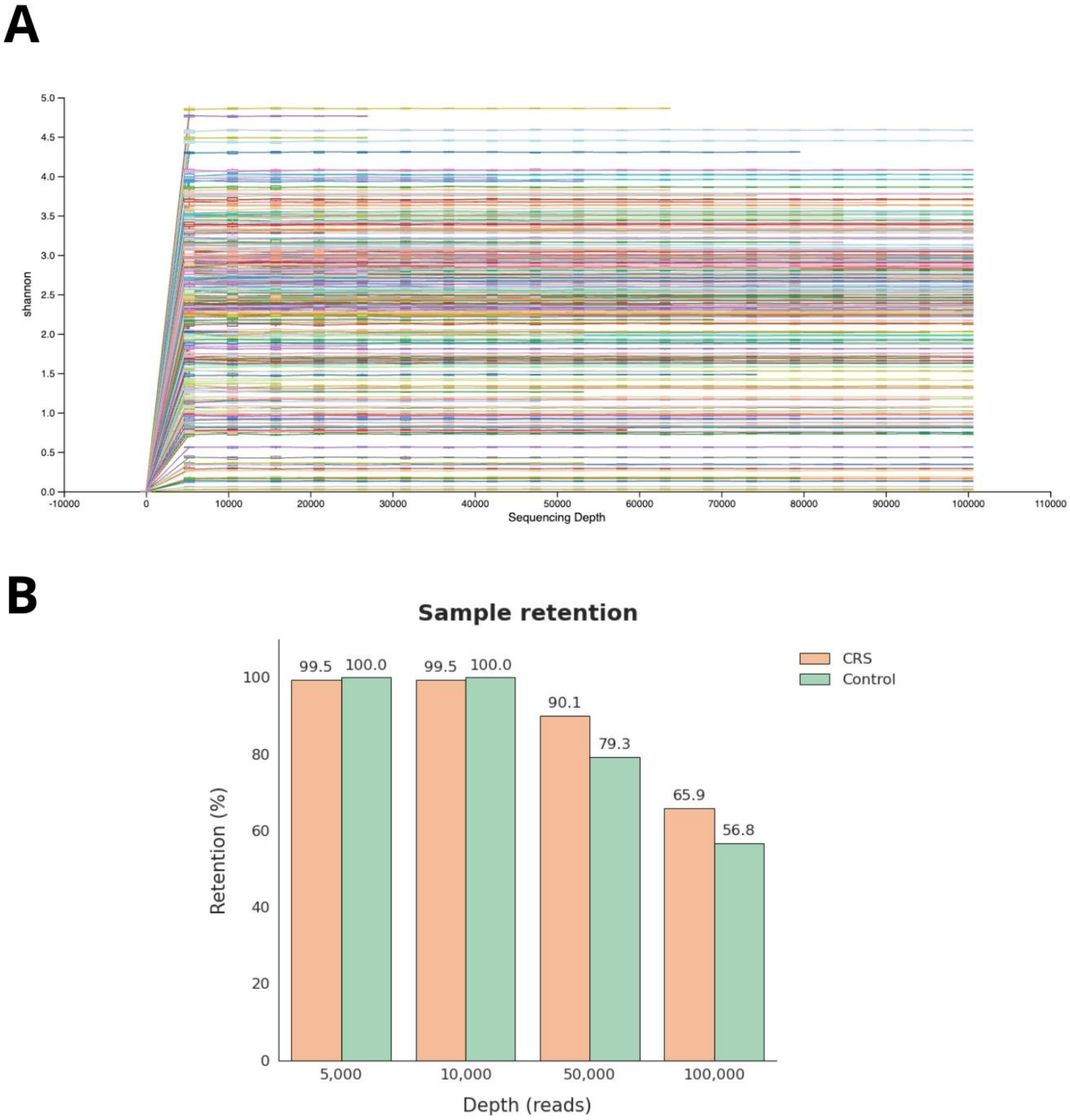

**(A)** Rarefaction curves showing Shannon diversity as a function of sequencing depth. Each line represents an individual sample. **(B)** Percentage of samples retained in CRS and control groups at minimum sequencing depths of 5,000, 10,000, 50,000, and 100,000 reads. Values above the bars indicate the percentage retained within each group.

**Supplementary Figure 5.** Overview of sample filtering and dataset preparation.

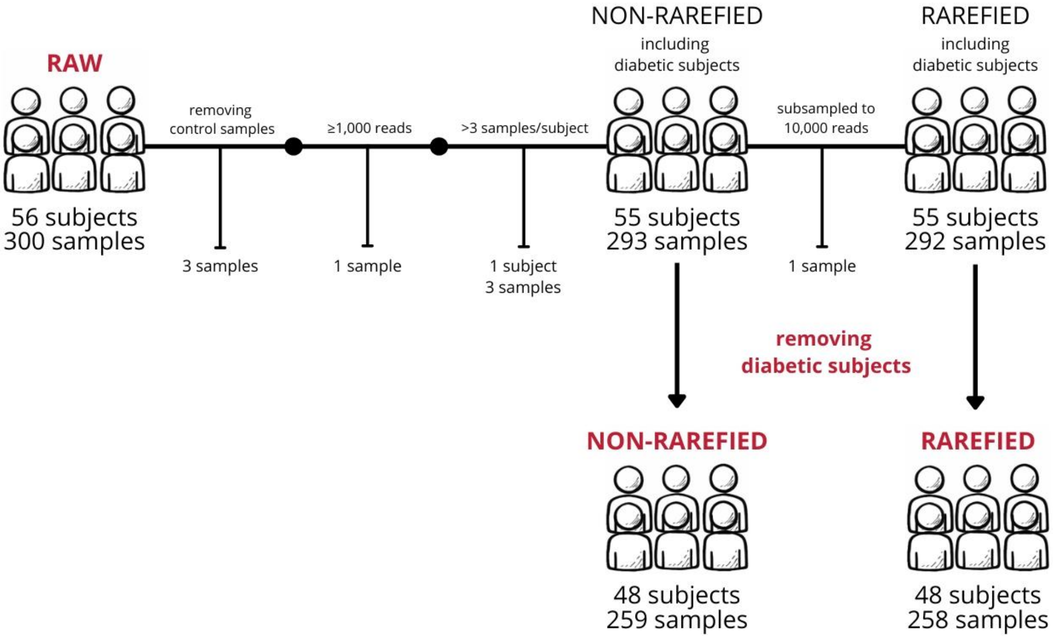

**Supplementary Table 6.** Sample and species counts across datasets.

| | Raw | Non-rarefied | Rarefied | Non-rarefied (excluding subjects with diabetes) | Rarefied (excluding subjects with diabetes) |
|---|---|---|---|---|---|
| Number of samples | 300 | 293 | 292 | 259 | 258 |
| Number of species | 1836 | 1822 | 1524 | 1699 | 1418 |
| Number of species after 0.1% threshold | 716 | 701 | 720 | 622 | 644 |

The analysis included the raw dataset, the non-rarefied dataset, the filtered dataset after exclusion of samples from individuals with diabetes, and the corresponding rarefied datasets. The rationale for the exclusion of samples from individuals with diabetes is described in the “Exclusion of outlier samples from patients with diabetes”.

### **Supplementary Note 6:** Batch effect assessment

Full models included study group and sequencing batch as categorical fixed effects and a participant-specific random intercept. Models were fitted by maximum likelihood using statsmodels in Python. For each PCoA axis, the batch effect was assessed by comparing the full model with a reduced model containing a study group and the same random-intercept structure. P-values from the three axis likelihood-ratio tests were adjusted for multiple testing using the Holm-Bonferroni method. P-values were obtained from an asymptotic chi-square distribution. This analysis assessed batch effects with the selected axes rather than providing a global test of the complete dissimilarity matrix. The first three PCoA axes accounted for 16.60%, 12.48%, and 11.43% of the variation reported by PCoA, respectively (40.52% cumulatively). After adjustment for study group and inclusion of a participant-specific random intercept, no axis showed a statistically significant association with sequencing batch following Holm correction (PC1: likelihood-ratio statistic = 22.38, adjusted $p = 0.149$; PC2: 13.33, adjusted $p = 0.423$; PC3: 22.17, adjusted $p = 0.149$; 13 degrees of freedom for each test). These findings did not provide evidence of batch-associated variation on the examined axes but do not exclude batch effects elsewhere in the microbiome composition.

**Supplementary Figure 6.** Batch effect assessment.

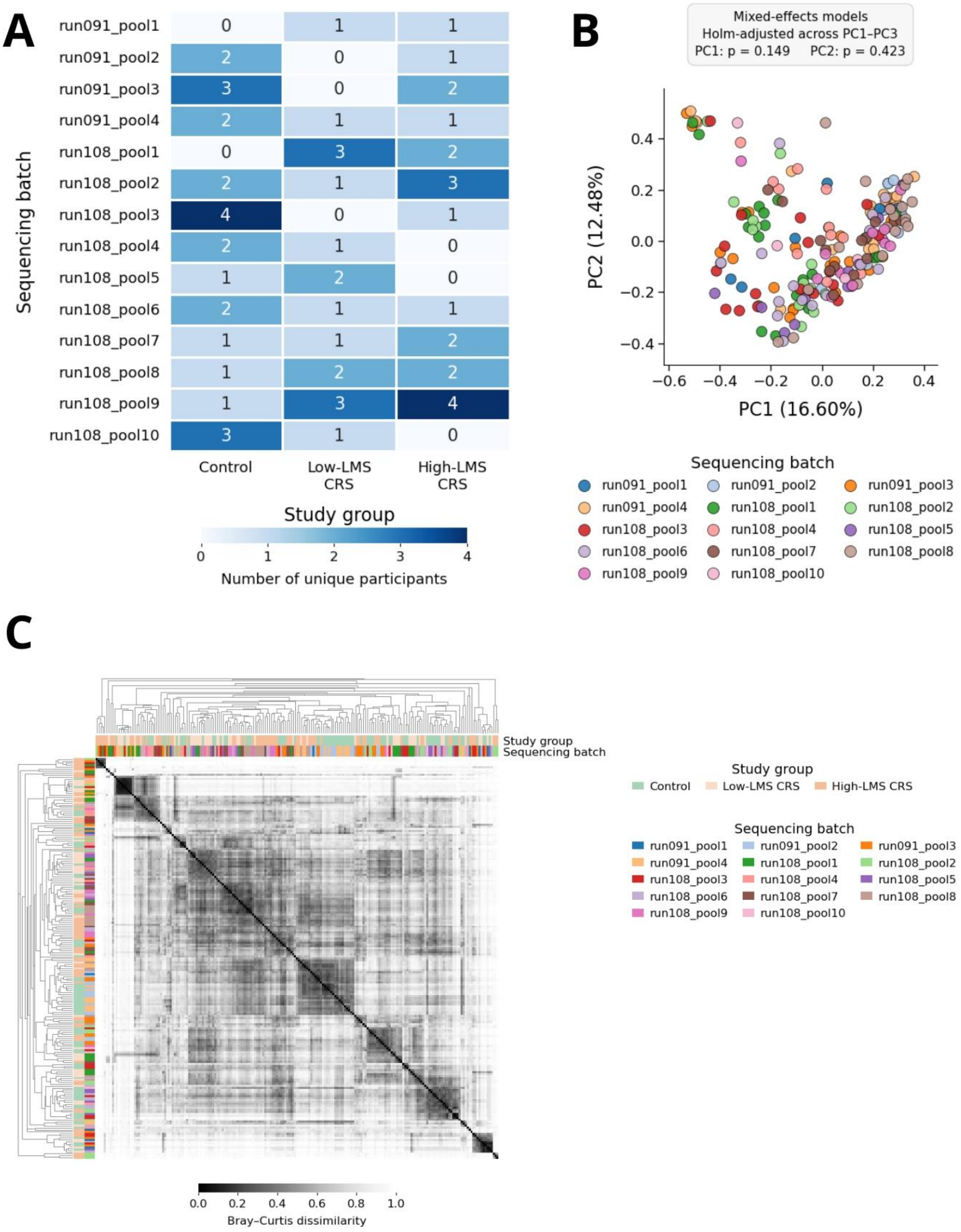

**(A)** Distribution of participants across sequencing batches by study group. Cell values indicate the number of unique participants with at least one baseline sample in each sequencing run_pool combination. Participants represented in multiple batches are counted once in each batch. **(B)** PCoA of Bray-Curtis dissimilarities among baseline samples. Each point represents a sample, coloured by sequencing batch. **(C)** Hierarchical clustering of microbiome samples. The heatmap shows pairwise Bray-Curtis dissimilarities between samples. Annotation bars indicate study group and sequencing batch, defined by the sequencing run and pool combination.

### **Supplementary Note 7:** Examples of participant dashboards

**Supplementary Figure 7.** Participant dashboards showing longitudinal clinical measures and microbial composition.

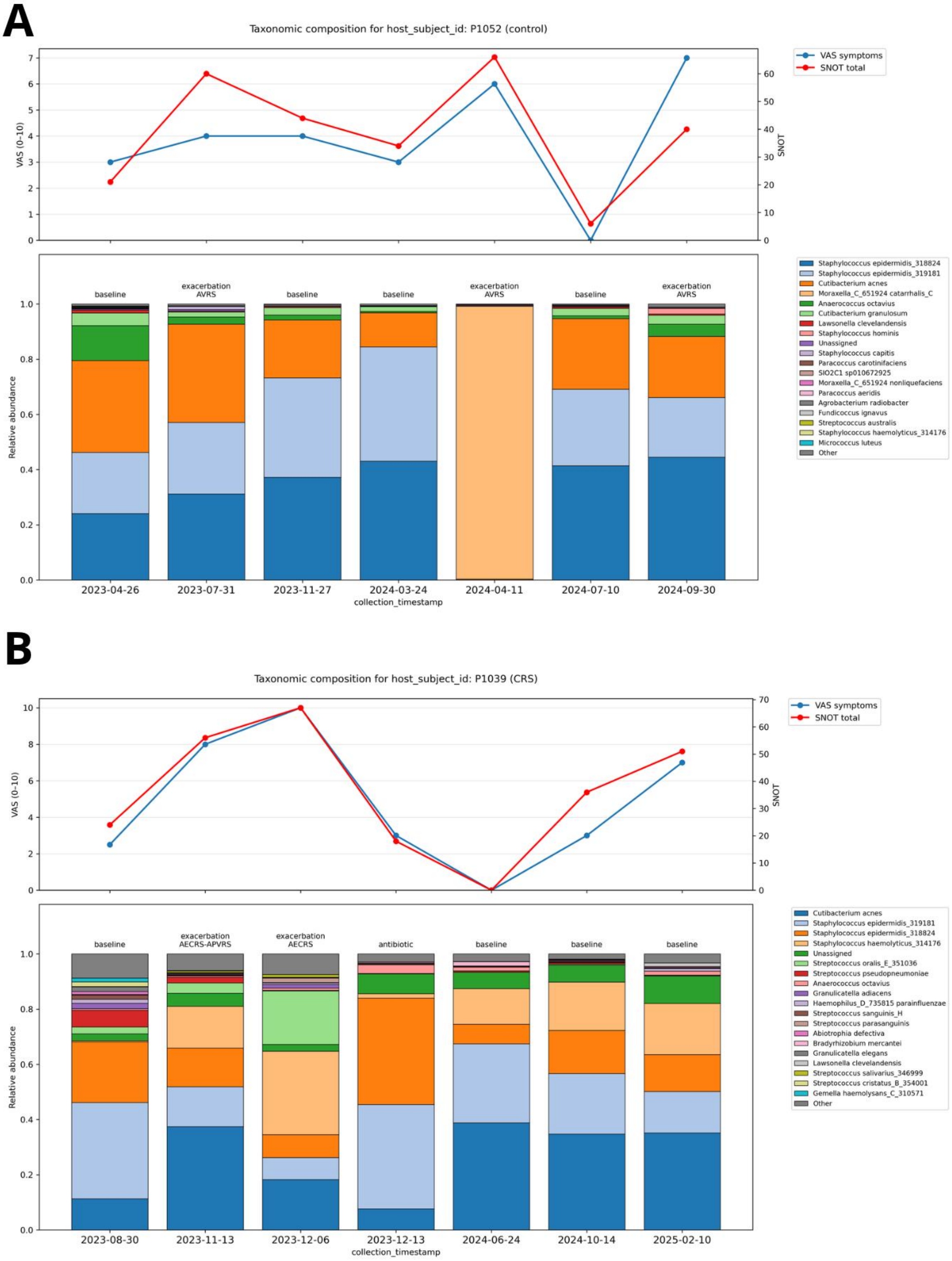

Examples are shown for a control participant (A; P1052) and a participant with chronic rhinosinusitis (CRS; B; P1039). The upper plots on the dashboard show visual analogue scale symptom scores (VAS; blue, left axis) and Sino-Nasal Outcome Test total scores (SNOT; red, right axis). The lower plots show the relative abundance of microbial taxa in each sample. Colours correspond to the taxa listed in each panel’s legend. Labels above the bars indicate the recorded clinical status or antibiotic-related sampling category.

### **Supplementary Note 8:** Exclusion of outlier samples from patients with diabetes

**Supplementary Figure 8.** PCoA biplots based on Jaccard dissimilarities before and after Exclusion of outlier samples from patients with diabetes

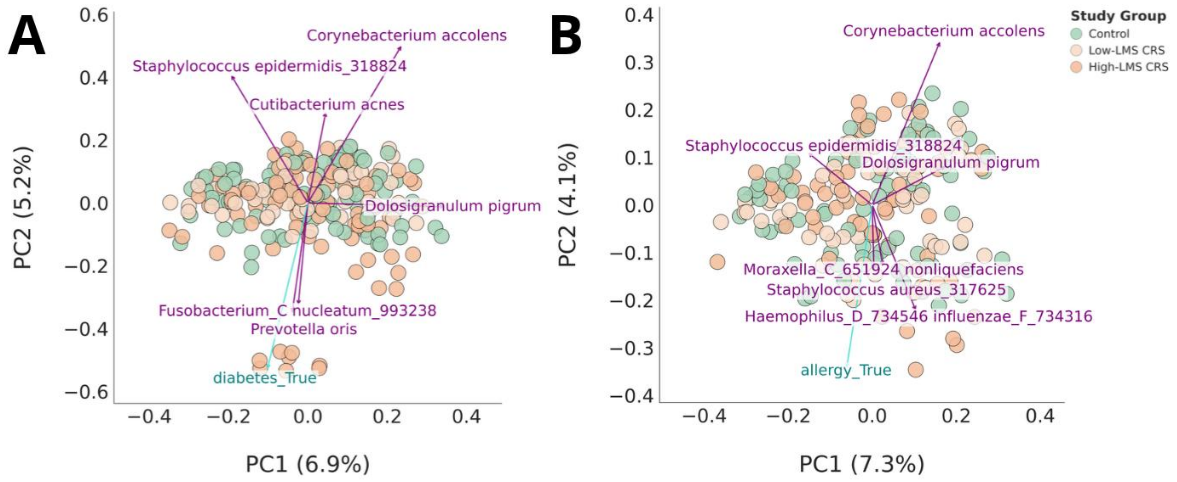

PCoA biplots based on Jaccard dissimilarities before **(A)** and after **(B)** exclusion of patients with diabetes. Points represent individual samples, colored by study group. Purple and teal arrows represent the taxa and metadata variables most strongly correlated with the first two PCoA axes, respectively.

### **Supplementary Note 9:** Sinonasal microbiome diversity

We compared beta-diversity distances within the same individual (*Within-person*) and between different individuals (*Between-person*) across control, low-LMS CRS, and high-LMS CRS groups using both Jaccard and Bray-Curtis metrics. Across all study groups and metrics, intra-individual microbiome variability was lower than inter-individual variability ($p < 0.001$), confirming that the sinonasal microbiome exhibits a personalized profile. Linear mixed-effects modeling (LMM) accounting for subject identity as a random effect revealed that intra-individual Bray-Curtis dissimilarity remained relatively stable across clinical groups (control mean = 0.444; low-LMS CRS mean = 0.472; high-LMS CRS mean = 0.532). Although a numerical increase in within-person variability was observed in patients with high-LMS CRS compared to controls, this difference did not reach statistical significance ($p = 0.095$). Similarly, no significant differences were observed between low-LMS CRS and control ($p = 0.617$) or between low-LMS and high-LMS CRS ($p = 0.305$).

Shannon diversity was compared between study groups using a linear mixed-effects model, with the study group included as a fixed effect and a random intercept for each participant to account for repeated samples. The model was fitted using restricted maximum likelihood. Pairwise group differences were assessed using two-sided Wald tests, and p-values were adjusted for multiple comparisons using the Holm method. The estimated mean differences were −0.095 for Control versus Low-LMS CRS (95% CI: −0.363 to 0.174; p-adj = 0.654), −0.233 for Control versus High-LMS CRS (95% CI: −0.485 to 0.020; p-adj = 0.212), and −0.138 for Low-LMS versus High-LMS CRS (95% CI: −0.413 to 0.138; p-adj = 0.654).

**Supplementary Figure 9.** Boxplots of intra-individual and inter-individual microbiome variability; Alpha diversity over time; PCoA of beta diversity by Shannon index

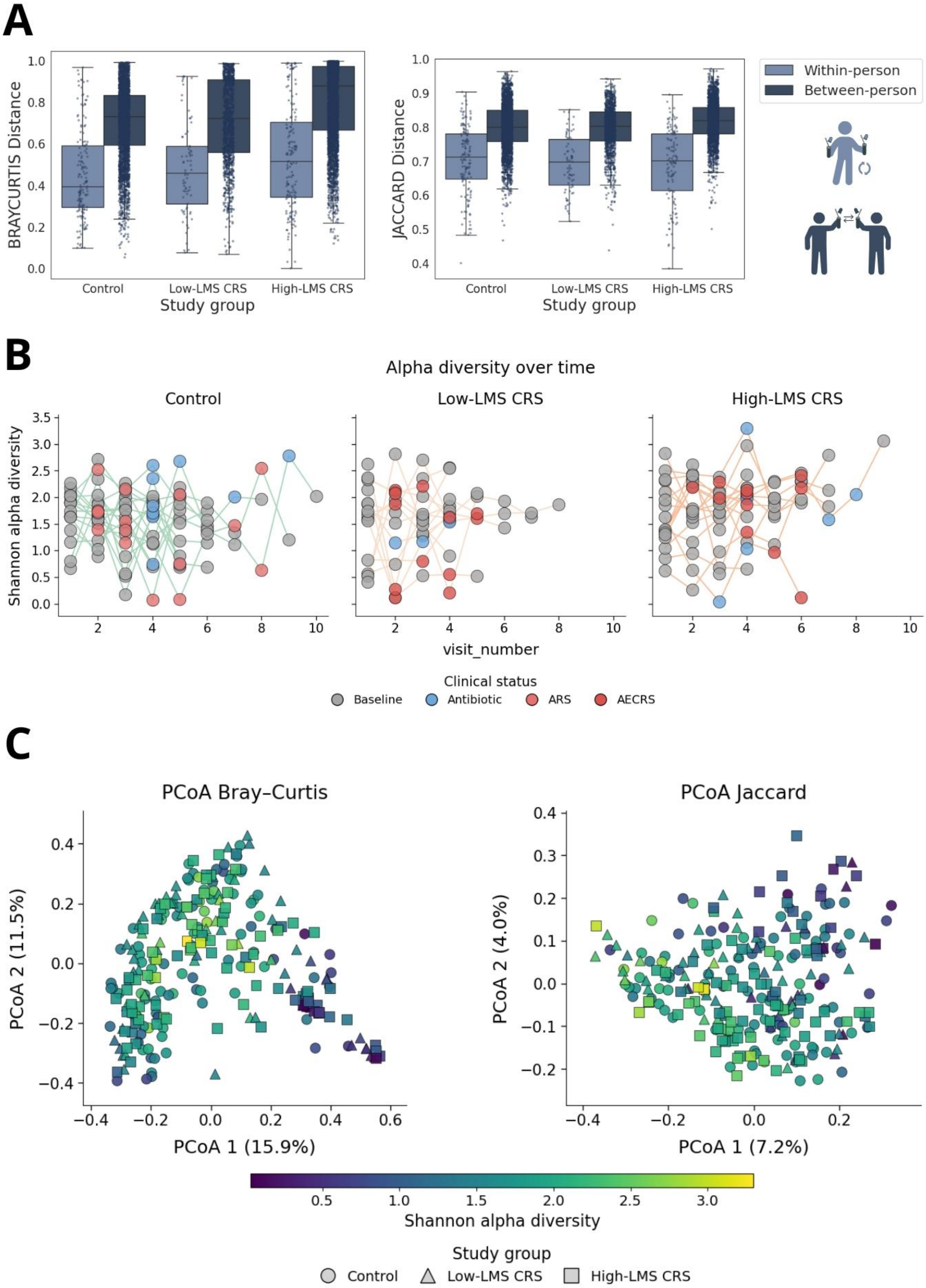

**(A)** Boxplots of intra-individual (within-person) and inter-individual (between-person) microbiome variability based on Jaccard (left panel) and Bray-Curtis (right panel). Pairwise

distances were calculated among baseline samples, with sample pairs classified as within-person when both samples were collected from the same individual and as between-person when they were collected from different individuals. **(B)** Longitudinal changes in alpha diversity by study group. Each point represents a sample, and lines connect samples collected from the same participant. Point colours indicate clinical status: baseline, antibiotic, ARS or AECRS. Line colours correspond to study groups. All panels use the same axis scales. **(C)** Beta diversity and Shannon alpha diversity across study groups. Principal coordinates analysis based on Bray-Curtis (left) and Jaccard (right) dissimilarities. Each point represents one sample. Point shapes indicate the control, low-LMS CRS and high-LMS CRS groups, while colours represent the Shannon diversity index on a common scale. Percentages on the axes indicate the variation explained by each coordinate.

### **Supplementary Note 10:** Sinonasal core microbiome

**Supplementary Figure 10.** Relative abundance and participant-level prevalence of core taxa across study groups.

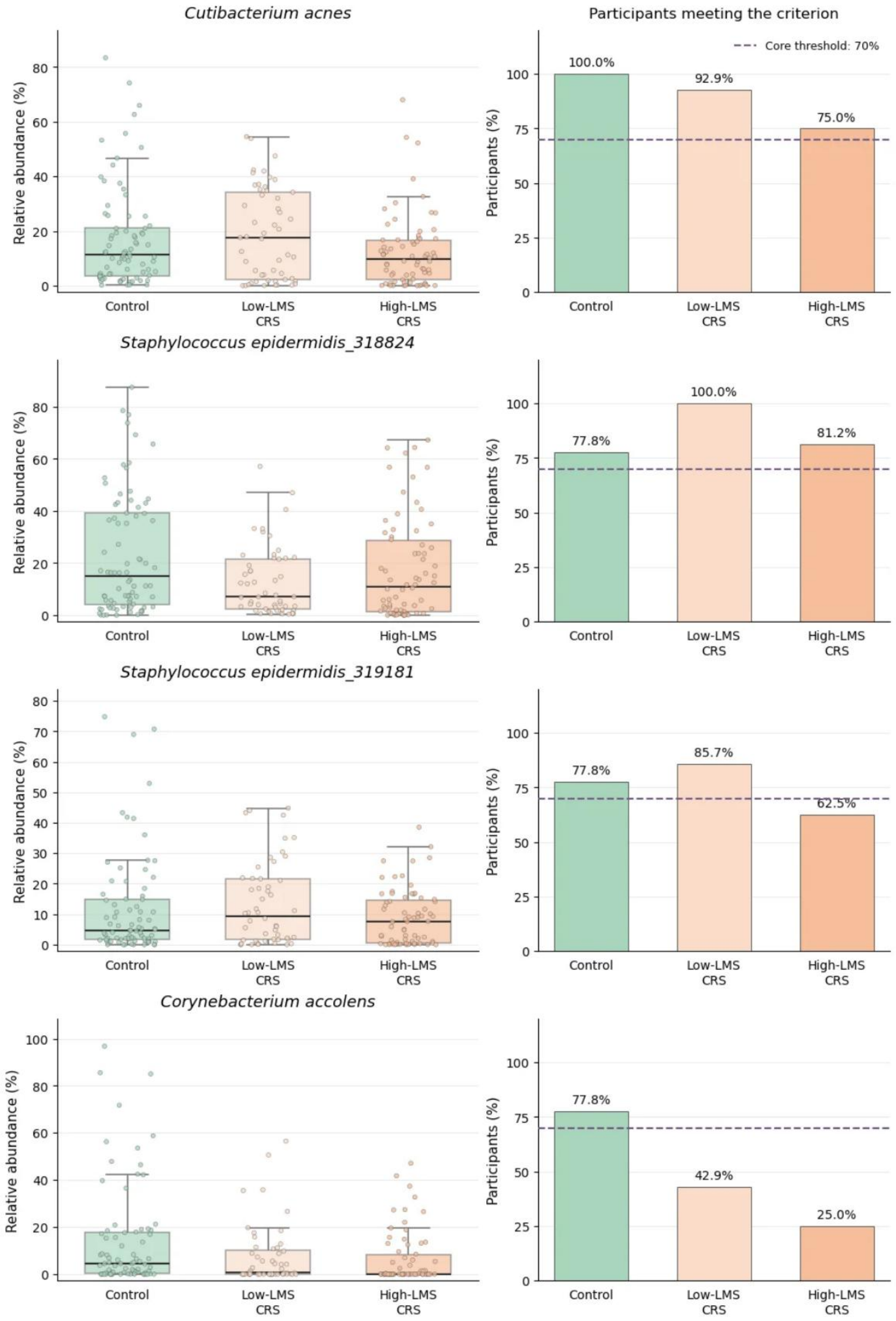

Each row represents a taxon classified as core in at least one study group. **Left**: relative abundance in baseline samples. Points represent individual samples, including zero values.

**Right**: percentage of participants meeting the predefined criterion for each taxon. The dashed line indicates the participant threshold used for core classification.

### **Supplementary Note 11:** The most prevalent and abundant taxa

Taxa are ordered by decreasing mean relative abundance.

**Supplementary Table 7.** Summary of the 20 most abundant and prevalent taxa identified in baseline samples from the control group.

| Taxon | Median Relative Abundance (%) | Mean Relative Abundance (%) | Prevalence (%) |
| --- | --- | --- | --- |
| Staphylococcus epidermidis_318824 | 14.91 | 22.83 | 100.00 |
| Cutibacterium acnes | 11.24 | 17.29 | 100.00 |
| Corynebacterium accolens | 4.51 | 14.10 | 86.25 |
| Staphylococcus epidermidis_319181 | 4.70 | 11.75 | 98.75 |
| Staphylococcus aureus_317625 | 0.00 | 5.48 | 68.75 |
| Dolosigranulum pigrum | 0.00 | 4.25 | 28.75 |
| Mycobacterium litorale | 0.00 | 2.70 | 40.00 |
| Unassigned | 1.57 | 2.26 | 100.00 |
| Anaerococcus octavius | 0.57 | 2.24 | 77.50 |
| Corynebacterium propinquum | 0.00 | 1.96 | 21.25 |
| Moraxella_C lincolnii | 0.00 | 1.60 | 13.75 |
| Corynebacterium kefirresidentii | 0.56 | 1.38 | 91.25 |
| Anaerococcus nagyae | 0.06 | 1.19 | 63.75 |
| Peptoniphilus_A lacydonensis | 0.00 | 1.16 | 60.00 |
| Lawsonella clevelandensis | 0.17 | 0.77 | 71.25 |
| Finegoldia magna_H | 0.07 | 0.74 | 70.00 |
| Streptococcus mitis_AR_353295 | 0.00 | 0.73 | 43.75 |
| Staphylococcus capitis | 0.04 | 0.67 | 83.75 |
| Cutibacterium granulosum | 0.33 | 0.61 | 83.75 |

**Supplementary Table 8.** Summary of the 20 most abundant and prevalent taxa identified in baseline samples from the Low-LMS CRS group.

| Taxon | Median Relative Abundance (%) | Mean Relative Abundance (%) | Prevalence (%) |
|---|---|---|---|
| Cutibacterium acnes | 17.41 | 18.77 | 100.00 |
| Staphylococcus epidermidis_319181 | 9.45 | 13.32 | 100.00 |
| Staphylococcus aureus_317625 | 0.00 | 13.10 | 76.92 |
| Staphylococcus epidermidis_318824 | 7.07 | 12.69 | 100.00 |
| Corynebacterium accolens | 0.67 | 7.51 | 86.54 |
| Dolosigranulum pigrum | 0.00 | 6.72 | 36.54 |
| Unassigned | 2.39 | 3.50 | 100.00 |
| Corynebacterium propinquum | 0.00 | 3.49 | 19.23 |
| Moraxella_C_651924 nonliquefaciens | 0.00 | 3.21 | 25.00 |
| Anaerococcus octavius | 0.85 | 2.05 | 92.31 |
| Corynebacterium kefirresidentii | 0.72 | 1.42 | 94.23 |
| Corynebacterium kroppenstedtii | 0.00 | 1.15 | 38.46 |
| Peptoniphilus_A lacydonensis | 0.26 | 1.08 | 76.92 |
| Staphylococcus haemolyticus_314176 | 0.00 | 1.04 | 61.54 |
| Staphylococcus capitis | 0.04 | 1.02 | 78.85 |
| Anaerococcus nagyae | 0.06 | 0.76 | 71.15 |
| Cutibacterium granulosum | 0.19 | 0.62 | 80.77 |
| Finegoldia magna_H | 0.01 | 0.49 | 65.38 |
| Staphylococcus lugdunensis | 0.00 | 0.36 | 34.62 |
| SIO2C1 sp010672925 | 0.00 | 0.34 | 42.31 |

**Supplementary Table 9.** Summary of the 20 most abundant and prevalent taxa identified in baseline samples from the High-LMS CRS group.

| Taxon | Median Relative Abundance (%) | Mean Relative Abundance (%) | Prevalence (%) |
|---|---|---|---|
| Staphylococcus epidermidis_318824 | 11.06 | 17.44 | 100.00 |
| Cutibacterium acnes | 9.60 | 12.34 | 100.00 |
| Staphylococcus epidermidis_319181 | 7.56 | 8.79 | 100.00 |
| Staphylococcus aureus_317625 | 0.00 | 7.23 | 77.14 |
| Corynebacterium accolens | 0.01 | 6.24 | 78.57 |
| Haemophilus_D_734546 influenzae_F_734316 | 0.00 | 5.80 | 14.29 |
| Anaerococcus octavius | 2.06 | 3.54 | 88.57 |
| Unassigned | 1.92 | 2.98 | 100.00 |
| Peptoniphilus_A lacydonensis | 1.15 | 2.76 | 81.43 |
| Staphylococcus intermedius | 0.00 | 2.50 | 10.00 |
| Corynebacterium pseudodiphtheriticum | 0.00 | 2.29 | 20.00 |
| Corynebacterium kefirresidentii | 0.84 | 2.12 | 100.00 |
| Anaerococcus nagyae | 0.25 | 1.89 | 88.57 |
| Finegoldia magna_H | 0.40 | 1.75 | 74.29 |
| Moraxella_C_651924 nonliquefaciens | 0.00 | 1.73 | 22.86 |
| Staphylococcus haemolyticus_314176 | 0.00 | 1.70 | 51.43 |
| Streptococcus pneumoniae | 0.00 | 1.64 | 34.29 |
| Dolosigranulum pigrum | 0.00 | 1.49 | 27.14 |
| Mycobacterium litorale | 0.00 | 1.48 | 15.71 |
| Streptococcus oralis_E_351036 | 0.00 | 1.20 | 52.86 |

### **Supplementary Note 12:** Beta diversity in bloom and non-bloom episodes

These comparisons were intended as a descriptive assessment rather than an independent validation, as some of the observed patterns were expected given the bloom-detection criteria. Within-participant beta diversity was assessed using pairwise Bray–Curtis and Jaccard metrics for comparisons between baseline and acute-episode samples, as well as between the two baseline samples.

Bray–Curtis dissimilarity analysis showed that, in acute sinonasal episodes with a bacterial bloom, microbiome composition changed during the event and tended to return to baseline afterward. In episodes without a bacterial bloom, the changes during the event were not significantly greater than the fluctuations observed at baseline (Supplementary Figure 10A). The differences were higher for the Bray–Curtis metric, which accounts for differences in taxon abundances between samples, but not for the Jaccard metric, which is based on the presence or absence of taxa.

**Supplementary Table 10.** Within-participant beta diversity according to bloom status

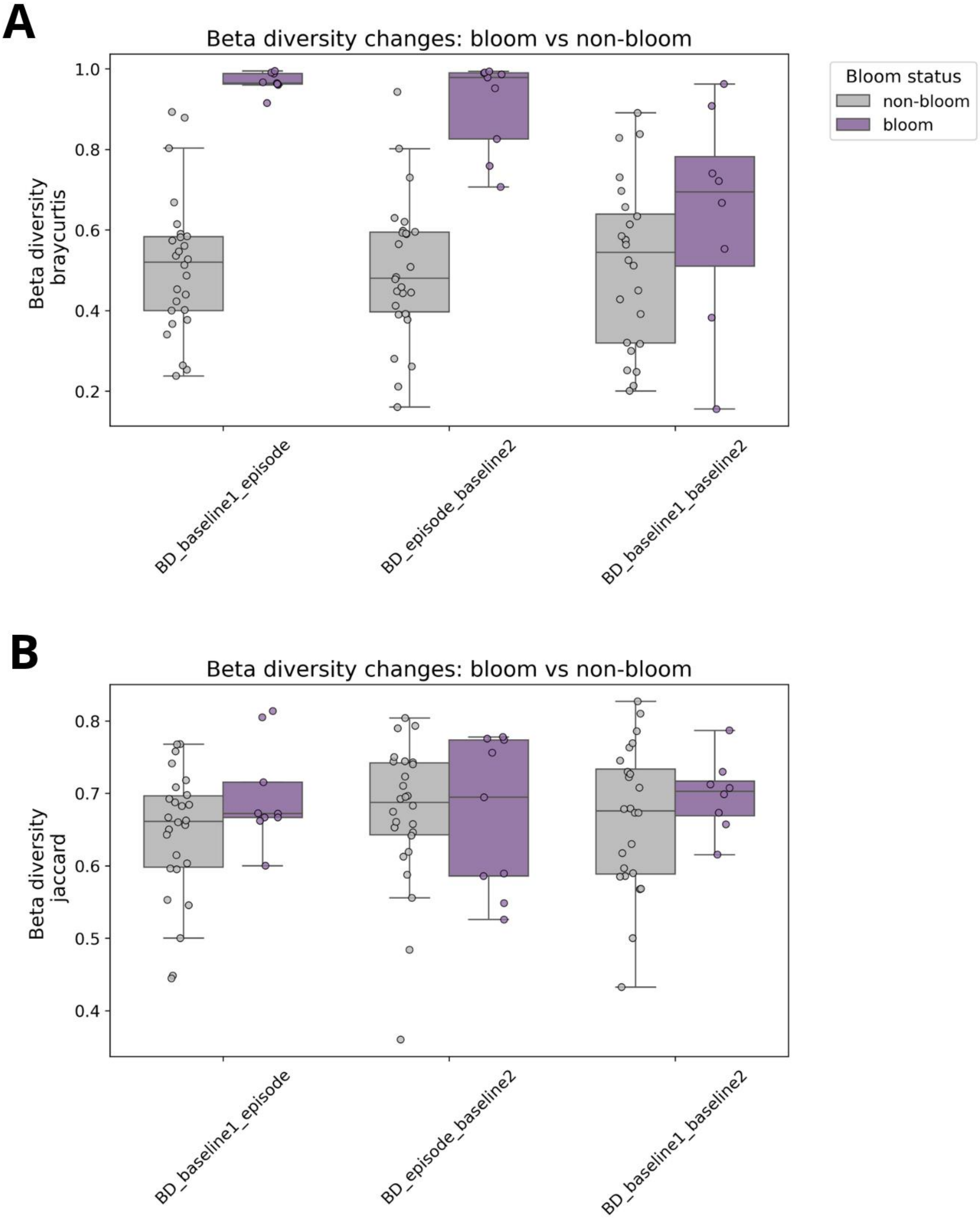

Comparison of beta-diversity distances between samples obtained before, during, and after an acute sinonasal event (ARS or AECRS). Beta diversity was measured using the Bray–Curtis **(A)** and Jaccard **(B)** metrics. Grey indicates non-bloom episodes and purple indicates bloom episodes. Each point represents a sample-pair comparison. **BD_baseline1_episode:** beta-diversity distance between the last baseline sample collected before the episode and the sample collected during the episode; **BD_episode_baseline2:** beta-diversity distance between the sample collected during the episode and the first baseline sample collected after the episode; **BD_baseline1_baseline2:** beta-diversity distance between the last baseline sample collected before the **event** and the first baseline sample collected after the **event**.
